# Brain2M: millimeter-resolution genetic atlas of the human brain

**DOI:** 10.64898/2026.12.28.26371619

**Authors:** Xingzhong Zhao, Ziqian Xie, Sheikh Muhammad Saiful Islam, Tian Xia, Li-San Wang, Paul M. Thompson, Han Chen, Shuiwang Ji, Myriam Fornage, Degui Zhi, Alzheimer’s Disease Neuroimaging Initiative (ADNI)

## Abstract

Common genetic variants shape human brain structure and function, yet the spatial extent and anatomical specificity of their effects remain poorly understood. Here, we present Brain2M, a millimeter-resolution genetic atlas of T1-weighted MRI intensity, built by testing 8.9 million variants at each of 2,075,298 voxels in 33,417 UK Biobank participants, with replication in an additional 33,098 participants. Brain2M contains 20,020,400 significant variant-voxel associations, which group into 618 loci; 55.8% of locus lead variants and 13.9% of loci had no previously reported association, and 93.2% of loci replicated. A pooled analysis of all 66,515 participants identifies 1,162 loci. Every variant is released as a signed whole-brain map. Each locus has a characteristic anatomical footprint, from the locus coeruleus region at CYB561 to the basal ganglia at SLC39A8. Within a single anatomical region, one allele can increase intensity in some voxels and decrease it in others. Brain2M places disease-associated variants in precise anatomical context and is openly available (www.Brain2M.com).

**FRONT MATTER:** *Highlights:*

- Brain2M tests 8.9M variants at 2M brain voxels in 66,515 people, finding 1,162 loci
- A CYB561 variant’s footprint covers most of the locus coeruleus, a norepinephrine hub
- Voxel maps resolve sub-regional effects that regional traits (IDPs) average out
- Voxel intensity captures brightness and shape; 46% of loci do not overlap a VBM locus

## INTRODUCTION

Genome-wide association studies (GWAS) of brain imaging in population cohorts such as the UK Biobank have identified hundreds of loci associated with regional brain volumes, cortical thickness, surface area and diffusion measures, each defined as an average over a predefined region of interest (ROI) or atlas segmentation.^1–5^ Many of these regional traits are heritable and genetically correlated with cognitive and neuropsychiatric traits^2,5^. However, these associations do not reveal where within a given region the underlying genetic effects are localized. Regional averages treat each brain region as homogeneous, so the same association may reflect a genetic effect distributed throughout the region, a focal effect confined to a small subregion, or opposing effects that partly cancel one another. Effects that are confined to a few millimeters, that vary within a region, or that cross atlas boundaries may, therefore, be diluted or missed. Identifying them requires testing genetic associations at each position in the brain rather than within predefined parcels.

Voxel-wise genome-wide association studies (vGWAS) were developed to overcome this loss of spatial resolution by testing genetic associations directly at each brain voxel. Stein et al. introduced vGWAS with local brain volumes from tensor-based morphometry, using the effective number of genetic tests and extreme-value statistics to control for multiple comparisons,^6^ and applied the approach genome-wide to temporal lobe structure in Alzheimer’s disease.^7^ Subsequent methods aggregated genetic effects within genes by principal components regression,^8^ modeled high-dimensional genomic and imaging data jointly by sparse reduced-rank regression,^9,10^ selected genetic predictors by LASSO regression,^11^ exploited spatial dependence with kernel machines and random field theory,^12^ and extended association testing to functional phenotypes such as hippocampal surfaces.^13^ Computational advances included global sure independence screening with wild bootstrap inference,^14^ and non-iterative approximations to variance-component models that scale near-linearly with sample size, which enabled voxel-wise GWAS in 31,681 UK Biobank participants.^15^ Despite these advances, early vGWAS remained difficult to scale to a standardized, reusable framework for spatial neurogenetics. The main limitation was the difficulty of applying voxel-wise mapping at biobank scale. Direct vGWAS requires genome-wide testing across millions of spatially registered brain locations, consistent image normalization across individuals, calibration of spatially correlated statistics, and storage of SNP-wise whole-brain summary maps at a scale that can be queried, shared, and reused.^12,16–18^ Consequently, previous voxel-wise analyses were often implemented as study-specific mapping efforts rather than as broadly accessible resource-building frameworks.

In response to these practical constraints, large-scale imaging genetics advanced mainly through dimensionality reduction rather than direct voxel-wise testing. Atlas-defined imaging-derived phenotypes (IDPs) reduced millions of image elements to tractable anatomical or imaging-summary traits, enabling well-powered GWAS as imaging cohorts expanded.^1,3,19,20^ More recently, data-driven phenotyping approaches, including unsupervised deep learning-derived imaging phenotypes (UDIPs), have learned low-dimensional whole-brain representations directly from MRI and used these latent traits for genetic association testing.^21,22^ These approaches provide scalable routes for genetic discovery and can capture imaging variation that does not strictly follow atlas boundaries. Nevertheless, both conventional IDPs and learned phenotypes test genetic effects in compressed phenotype spaces. Consequently, variant effects are expressed with respect to regional or latent dimensions rather than directly at each spatial location in the brain.

Recent methods have tried to recover voxel-level information while retaining the computational advantages of dimensionality reduction.^18,23^ For example, representation learning-based voxel-level genetic analysis (RVGA) performs association testing on low-dimensional image representations and reconstructs voxel-level summary statistics, thereby reducing computational and storage burden while supporting downstream analyses such as voxel-wise heritability and genetic correlation estimation.^18^ This strategy provides an efficient way to approximate voxel-level genetic information, but the primary association tests are still performed in a reduced-dimensional space, and voxel-level statistics are subsequently inferred through reconstruction. Thus, the original vGWAS goal of directly estimating genetic effects at each spatial location has remained difficult to realize at a biobank scale.

Here we present Brain2M, a large-scale vGWAS resource. Using T1-weighted structural MRI voxel intensities as imaging phenotypes, we performed genome-wide association analyses across 2 million brain voxels and 8.9 million variants in 66,515 UK Biobank participants, enabled by the scalable TorchGWAS framework. Loci were defined in a discovery sample of 33,417 participants and tested in a held-out sample of 33,098; a pooled analysis of all 66,515 participants then identified 1,162 loci, and the maps of both the discovery and the pooled analyses are released online. Unlike ROI-derived traits, voxel intensities preserve spatial variation at native image resolution and capture biologically meaningful variation in the tissue properties that underlie T1 contrast.^24–26^ We represent each variant as a whole-brain effect map in a common anatomical space. Brain2M enables researchers to map where individual variants are associated with T1 intensity, compare their anatomical footprints, and identify candidate brain regions for independent testing.

## RESULTS

### Brain2M catalogs SNP-voxel associations across the whole brain

To map genetic effects on brain structure without first averaging the image into regions, we built Brain2M, a voxel-wise genetic atlas, from T1-weighted MRI and genotype data in a discovery sample of 33,417 UK Biobank participants (**Figure 1A**). After image and genotype quality control, we measured intensity at approximately 2 million brain voxels per participant and tested 8.9 million variants at each voxel with the GPU-accelerated framework TorchGWAS.^27^ A further 33,098 UK Biobank participants were held out for replication.

**Figure 1.**
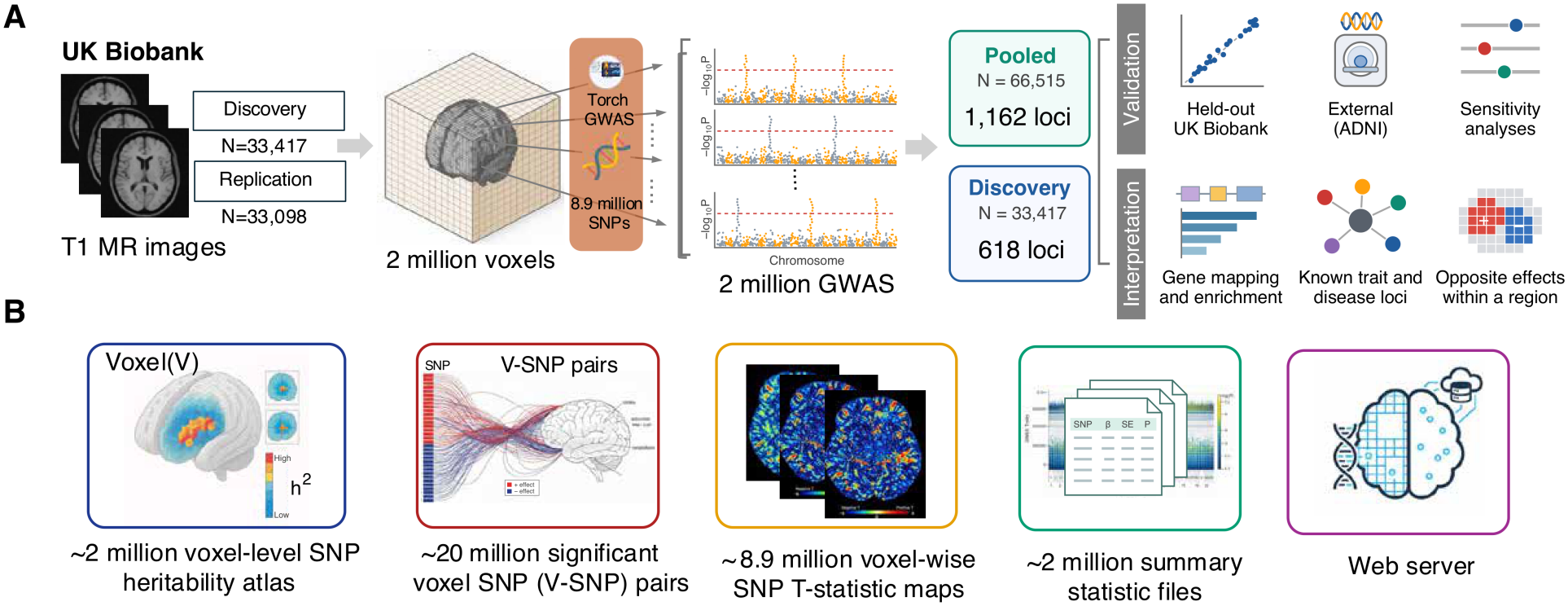
End-to-end voxel-wise GWAS framework and released resources. (A) Production. T1-weighted brain MRI from N = 66,515 participants (33,417 discovery, 33,098 replication) is mapped to a whole-brain mask (∼2 million voxels). Voxel-wise GWAS is performed across 8.9 million imputed SNPs, resulting in ∼2 million genome-wide association scans. The discovery scan identified 618 loci and the pooled scan 1,162 loci. Associations are validated in held-out UK Biobank participants, in ADNI and by sensitivity analyses, and interpreted by gene mapping and enrichment, by comparison with known trait and disease loci and by within-region analysis of effect direction. Plots in (A) are schematic. (B) Resources. The project releases four major community resources: a whole-brain voxel-level SNP-heritability (h²) atlas, ∼20 million study-wide significant voxel-SNP (V-SNP) pairs, ∼8.9 million SNP-specific voxel-wise T-statistic maps and ∼2 million per-voxel summary-statistic files, together with an interactive web server for visualization and query.

From the discovery scan we generated four resources (**Figure 1B**): (i) a whole-brain voxel-level SNP-heritability (h²) atlas, (ii) ∼20 million study-wide significant voxel-SNP associations, (iii) ∼8.9 million SNP-specific voxel-wise T-statistic maps, and (iv) ∼2 million per-voxel summary-statistic files. All are available through an interactive web server.

### A voxel-level heritability atlas of the whole brain

We estimated the SNP heritability of T1 intensity separately at each voxel (Figures 2A and S1; STAR Methods). The resulting map was strongly symmetric, with a Pearson correlation of 0.790 between homologous voxels in the two hemispheres (Figures 2A and 2B), and mean SNP heritability was higher in white matter than in gray matter (nominal Wilcoxon rank-sum P < 0.001, Figure 2C). The difference was robust to spatial-block resampling and to removing voxels near tissue boundaries, whereas permuting the genetic relationship matrix abolished the signal (Figure S1).

**Figure 2.**
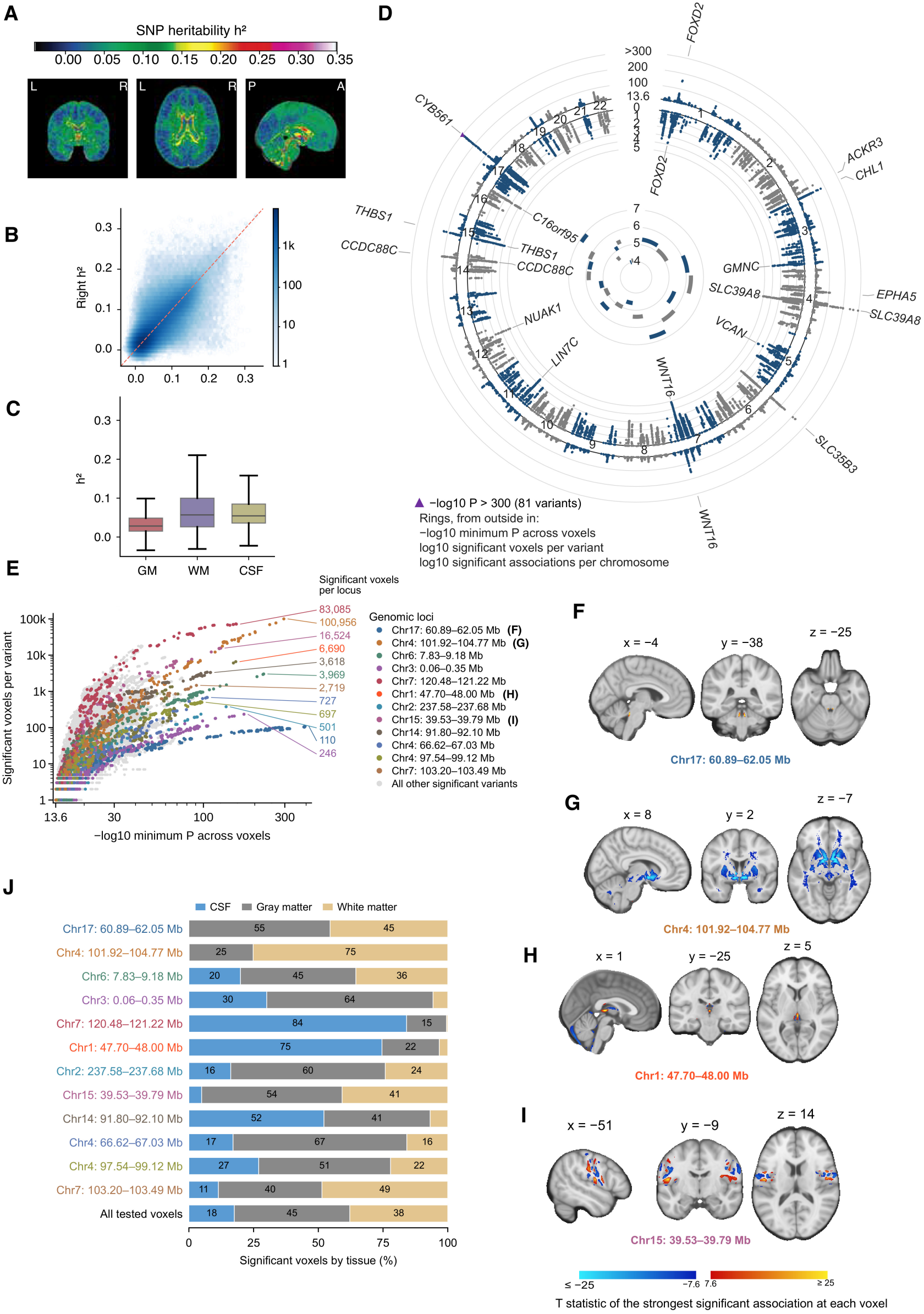
Voxel-level SNP heritability and the landscape of significant SNP-voxel associations. **(A)** Orthogonal views of voxel-wise h^2^ at 1-mm resolution. (**B)** Bilateral correspondence across homologous voxel pairs; color, point density; Pearson r = 0.790. **(C)** Distribution of finite h^2^ in gray matter (GM), white matter (WM), and CSF. Box center lines, medians; boxes, interquartile range; whiskers, 1.5 × IQR. Gray versus white matter, nominal P < 0.001, two-sided Wilcoxon rank-sum test; spatial-block resampling in Figure S1. **(D)** The 60,674 significant variants by chromosome. Outer ring, −log_10_ minimum P across 2,075,298 voxels (triangle, the 81 variants above 300); middle ring, log_10_ number of significant voxels per variant, increasing inward; inner ring, log_10_ number of significant associations per chromosome. Outer labels, the protein-coding gene nearest the lead SNP of the ten strongest loci; inner labels, the same for the ten loci with the largest footprints. **(E)** Minimum P against significant-voxel count for each variant. Colors, the 12 loci with the most significant lead SNPs (8,775 variants); gray, all other significant variants; numbers, unique significant voxels per locus; letters, the loci shown in (F)–(I). **(F–I)** Signed T maps of four loci (17q23.3, 4q24, 1p33 and 15q14) on sagittal, coronal and axial planes through the locus peak voxel (MNI coordinates in mm). Each voxel shows the T-statistic for the strongest significant association among the variants at the locus, with variant signs aligned with the lead SNP. **(J)** Share of significant voxels in the CSF, gray-matter and white-matter tissue classes for the 12 loci in (E); bottom row, all tested voxels. Significance throughout, P < 2.41 × 10^−14^; coordinates, GRCh37.

To compare heritability with other brain maps, we grouped voxels using the GIANT heritability-guided parcellation^28^ applied separately to each tissue class. This yielded 120 parcels, 83 in gray matter and 37 in white matter (Figure S2A). Parcel heritability ranged from 0.013 to 0.207 with a mean of 0.046 (Figure S2B). It was highest along the lateral ventricles, in temporal white matter, and in the corpus callosum. This regional variation agrees with heritability estimates for other structural phenotypes.^1,4,29^ The parcels also resembled established atlases (Figure S2C). Adjusted mutual information was highest with AAL3 (0.701),^30^ followed by Schaefer200 (0.663)^31^ and MUSE (0.639),^32^ and it was lower with the Yeo functional networks (0.402 for Yeo17 and 0.265 for Yeo7).^33^ In white matter, it was 0.475 with the published GIANT parcellation and 0.358 with the JHU ICBM-DTI-81 white-matter labels, against 0.513 between these two reference atlases.^34^ The heritability-defined parcels thus follow the major anatomical divisions and resemble regional parcellations more closely than large-scale functional networks.

The heritability atlas also tracked an independent in vivo measure of tissue composition, the HCP S1200 group-average T1w/T2w ratio map, a validated proxy for cortical and subcortical myelination.^26,35^ Parcel heritability and mean T1w/T2w ratio were strongly correlated in both tissue classes (Pearson r = 0.778 in gray matter and 0.736 in white matter; Figures S2D and S2E). Correlations with raw T1w intensity, from which the ratio is partly computed, were weaker (r = 0.698 and 0.634; Figure S3). This result agrees with the myelin-related transcriptomic signature of the T1w/T2w ratio^36^ and with the heritability of white-matter microstructure.^37,38^

### Voxel-wise GWAS maps 20 million variant-voxel associations across the brain

To evaluate the genetic architecture of the whole brain at 1-mm resolution, we ran a GWAS at each of the 2,075,298 voxels and set the study-wide significance threshold at P < 5 × 10^−8^ / 2,075,298 = 2.41 × 10^−14^, the genome-wide threshold corrected for the number of voxels. The genomic inflation factor λ*_GC_* had a median of 1.016 across the 2,075,298 voxels and exceeded 1.05 at 13.3% and 1.10 at 2.6% of voxels (Figure S4). At the study-wide threshold, we identified 20,020,400 significant SNP-voxel associations involving 60,674 SNPs and 292,731 voxels. They were unevenly distributed across the genome: chromosomes 17, 7 and 4 carried 7.19, 4.48 and 1.86 million associations (Figure 2D).

Significant associations concentrated in highly heritable voxels: the probability of detecting at least one association rose sigmoidally with voxel heritability, and the number of associations per voxel increased across heritability bins (Figures S5A and S5B). Discovery rates in the three higher heritability strata were 5.4 to 11.1 times those of the lowest (Figure S5C). Associated voxels formed contiguous patterns, and homologous locations shared significant variants more often than randomly paired locations (Figures S5D, S5E, and S4). White matter accounted for more significant SNP-voxel pairs than gray matter (8.82 million versus 3.46 million), while gray matter contained more distinct associated variants (43,688 versus 28,577; Figures S5F–S5H).

To quantify the distribution pattern of each association, we defined a variant’s footprint as the set of voxels at which it reached study-wide significance. Across the 60,674 significant variants, the median footprint was 15 voxels (IQR, 3–93), and 46,387 variants (76.5%) had footprints smaller than 100 voxels (Figure 2D). A uniform effect confined to 15 voxels within an average AAL3 parcel would contribute about 0.13% of its local magnitude to the parcel mean, so region-level phenotypes would miss most Brain2M associations. We also found that peak significance was a poor guide to footprint size: among the 8,775 significant variants in the 12 loci with the most significant lead SNPs, the two metrics were related differently at each locus (Figure 2E). The strongest locus, at 17q23.3, reached a peak −log₁₀(P) of 394.4 with 110 significant voxels, whereas the 4q24 and 7q31.31 footprints covered 100,956 and 83,085 voxels.

Footprints also differed in location and direction of effect (Figures 2F–2I). The 17q23.3 footprint was confined to the brainstem and uniformly positive, whereas 99.9% of the 4q24 footprint, which covered deep white matter and the basal ganglia, was negative. At 15q14, positive and negative associations occurred side by side in bilateral peri-central and opercular cortex. Tissue composition also varied among extensive footprints. White matter accounted for 75% of the 4q24 footprint. At 7q31.31, 84% of the footprint fell in the CSF tissue class and 0.5% in white matter (Figure 2J).

### Brain2M identifies 618 loci with locus-specific anatomical footprints in the discovery cohort

To define genomic loci, we performed linkage disequilibrium (LD)-based clumping of the 60,674 significant variants, using each variant’s minimum P value across all voxels as its summary statistic. This procedure yielded 1,025 uncorrelated lead SNPs (r² < 0.1), which, after merging LD blocks within 250 kb and excluding the extended MHC region, defined the 618 discovery loci used throughout the study (Tables S1 and S2).

Of the 618 locus lead SNPs, 345 (55.8%) had no genome-wide significant GWAS Catalog association for any trait (STAR Methods). At the level of loci, 86 of the 618 (13.9%) had no association with any trait among their candidate SNPs, 111 (18.0%) had associations but none with a brain-imaging trait, and 421 (68.1%) had a previously reported brain-imaging association (Table S2).

Table 1 lists the 10 loci with the strongest associations. Their lead-SNP footprints ranged from 109 voxels at 17q23.3 to 100,531 at 4q24, and all 10 associations replicated at the same voxel with the same direction of effect. Three of the lead SNPs, including rs2286571, have no GWAS Catalog entry of their own. Nine of the 10 loci contain a previously reported brain-imaging association; the locus near CHL1 has so far been linked only to traits other than brain imaging. Four loci (*SLC39A8*, *FOXD2*, *THBS1* and *CCDC88C*) carry a previously reported T1/T2 intensity-type trait.

**Table 1.** The 10 strongest Brain2M loci: anatomical footprint, replication, relevance to voxel intensity and previously reported associations at the same locus.

| **Locus and lead** SNP | **Brain territory** | **Peak −log10 P** | **Footprint and replication** | **Relevance to voxel intensity** | **Previously reported GWAS Catalog associations at the locus (reference)** |
|---|---|---|---|---|---|
| **1. CYB561 (5′ UTR) · rs2286571**<br>17q23.3; chr17:60.89–62.05 Mb; 53 ind. sig. SNPs | brainstem 100%. Lead footprint: superior cerebellar peduncle (R) 26.6%; vermis I–II 12.8%; bilateral. Brainstem Navigator: locus coeruleus 18% (80% of the nucleus), medial parabrachial 32% | 394.4 | 109 voxels, all positive. Replicated: −log10 P = 310.4, same direction | S · other brain structure | Lead SNP: no Catalog entry. Vertex-wise sulcal depth [structure]<sup>39</sup>‡; Vertex-wise cortical surface area [structure]<sup>39</sup>‡; Insomnia [brain]<sup>40</sup>‡; Height [non-brain]<sup>41</sup>‡. Locus total: 216 traits / 159 studies |
| **2. SLC39A8 (exonic) · rs13107325**<br>4q24; chr4:101.92–104.77 Mb; 65 ind. sig. SNPs | white matter 64%, deep gray 19%, cerebellum 13%. Lead footprint: putamen (L) 5.3%; anterior corona radiata (L) 3.9%; bilateral | 296.1 | 100,531 voxels, 99.9% negative. Replicated: −log10 P = 266.7, same direction | I · T1/T2 intensity-type | Lead SNP: 781 reported trait(s). Pallidum iron levels (quantitative susceptibility mapping) [intensity]<sup>42</sup>†; Substantia nigra iron levels (quantitative susceptibility mapping) [intensity]<sup>42</sup>†; Drinks per week [brain]<sup>43</sup>†; Diastolic blood pressure [non-brain]<sup>44</sup>†. Locus total: 1,308 traits / 397 studies |
| **3. near SLC35B3 (295 kb) · rs72831708**<br>6p24.3; chr6:7.83–9.18 Mb; 60 ind. sig. SNPs | cerebellum 76%, unlabeled 21%, brainstem 2%. Lead footprint: cerebellum IX (L) 19.7%; cerebellum X (L) 9.2%; bilateral | 225.6 | 3,026 voxels, 57% positive / 43% negative. Replicated: −log10 P = 217.5, same direction | S · other brain structure | Lead SNP: 5 reported trait(s). Cerebellar grey matter morphology (MOSTest) [structure]<sup>45</sup>†; Whole brain restricted isotropic diffusion (multivariate analysis) [structure]<sup>46</sup>†; Smoking initiation [brain]<sup>43</sup>‡; Height [non-brain]<sup>41</sup>‡. Locus total: 83 traits / 51 studies |
| **4. near CHL1 (143 kb) · rs17323863**<br>3p26.3; chr3:0.06–0.35 Mb; 55 ind. sig. SNPs | brainstem 59%, unlabeled 20%, cerebellum 18%. Lead footprint: middle cerebellar peduncle 31.6%; cerebellum III (L) 16.7%; bilateral | 172.9 | 234 voxels, 58% positive / 42% negative. Replicated: −log10 P = 160.6, same direction | B · brain, non-imaging | Lead SNP: no Catalog entry. Educational attainment [brain]<sup>47</sup>‡; CHL1 protein levels [non-brain]<sup>48</sup>‡. Locus total: 24 traits / 19 studies |
| **5. WNT16 (intronic) · rs3779381**<br>7q31.31; chr7:120.48–121.22 Mb; 53 ind. sig. SNPs | cortex 84%, unlabeled 8%, cerebellum 7%. Lead footprint: cerebellum crus II (R) 3.4%; middle occipital gyrus (R) 3.2%; bilateral | 156.0 | 72,060 voxels, 99.8% negative. Replicated: −log10 P = 138.5, same direction | S · other brain structure | Lead SNP: 22 reported trait(s). Unsupervised deep imaging phenotypes (UDIP-FA) [structure]<sup>22</sup>†; T1 brain MRIs Unsupervised Deep learning derived Imaging Phenotypes (dimension 6) [structure]<sup>21</sup>†; Pain (pleiotropy) [brain]<sup>49</sup>§; Heel bone mineral density [non-brain]<sup>50</sup>†. Locus total: 178 traits / 94 studies |
| **6. near FOXD2 (75 kb) · rs6658111**<br>1p33; chr1:47.70–48.00 Mb; 32 ind. sig. SNPs | cerebellum 44%, unlabeled 27%, cortex 8%. Lead footprint: cerebellum crus II (R) 6.5%; vermis X 1.8%; bilateral | 154.8 | 6,617 voxels, 12% positive / 88% negative. Replicated: −log10 P = 129.2, same direction | I · T1/T2 intensity-type | Lead SNP: 49 reported trait(s). MRI-derived phenotypes (MOSTest) (pleiotropy) [structure]<sup>51</sup>†; aseg global intensity 4th-Ventricle [intensity]<sup>3</sup>‡; Drinks per week [brain]<sup>43</sup>‡; Height [non-brain]<sup>41</sup>‡. Locus total: 140 traits / 66 studies |
| **7. near ACKR3 (95 kb) · rs2600761**<br>2q37.3; chr2:237.58–237.68 Mb; 19 ind. sig. SNPs | white matter 69%, cerebellum 23%, deep gray 7%. Lead footprint: splenium of corpus callosum 22.9%; hippocampus (L) 8.5%; bilateral | 135.9 | 376 voxels, 53% positive / 47% negative. Replicated: −log10 P = 98.3, same direction | S · other brain structure | Lead SNP: 2 reported trait(s). Right-hemisphere control network to thalamus white-matter structural connectivity [structure]<sup>52</sup>†; Left-hemisphere control network to thalamus white-matter structural connectivity [structure]<sup>52</sup>†. Locus total: 5 traits / 3 studies |
| **8. near THBS1 (239 kb) · rs2033939**<br>15q14; chr15:39.53–39.79 Mb; 16 ind. sig. SNPs | cortex 67%, white matter 33%. Lead footprint: postcentral gyrus (L) 26.1%; rolandic operculum (R) 11.0%; bilateral | 126.5 | 15,678 voxels, 45% positive / 55% negative. Replicated: −log10 P = 118.2, same direction | I · T1/T2 intensity-type | Lead SNP: 44 reported trait(s). Whole brain restricted isotropic diffusion (multivariate analysis) [structure]<sup>46</sup>†; wg lh intensity-contrast postcentral [intensity]<sup>3</sup>‡; Type 2 diabetes [non-brain]<sup>53</sup>‡. Locus total: 199 traits / 32 studies |
| **9. CCDC88C (0.5 kb) · rs1285847**<br>14q32.11; chr14:91.80–92.10 Mb; 33 ind. sig. SNPs | ventricle 46%, white matter 28%, deep gray 25%. Lead footprint: caudate (L) 21.6%; genu of corpus callosum 19.4%; bilateral | 110.1 | 3,333 voxels, 12% positive / 88% negative. Replicated: −log10 P = 77.2, same direction | I · T1/T2 intensity-type | Lead SNP: 6 reported trait(s). White matter hyperintensity volume [intensity]<sup>54</sup>†; Left-hemisphere default mode network to thalamus white-matter structural connectivity [structure]<sup>52</sup>†; Hearing aid use [brain]<sup>55</sup>§; Type 2 diabetes [non-brain]<sup>56</sup>‡. Locus total: 62 traits / 39 studies |
| **10. near EPHA5 (165 kb) · rs10031417**<br>4q13.2; chr4:66.62–67.03 Mb; 31 ind. sig. SNPs | cerebellum 88%, cortex 6%, unlabeled 5%. Lead footprint: vermis VIII 42.2%; cerebellum VIII (L) 18.4%; right-dominant | 105.3 | 678 voxels, 54% positive / 46% negative. Replicated: −log10 P = 94.6, same direction | S · other brain structure | Lead SNP: no Catalog entry. Cerebellar grey matter morphology (MOSTest) [structure]<sup>45</sup>‡; Brain region volumes [structure]<sup>5</sup>‡; Educational attainment [brain]<sup>47</sup>‡; Height [non-brain]<sup>41</sup>‡. Locus total: 14 traits / 16 studies |

Brain territory: composition of the locus footprint by atlas structure class (Table S2), followed by the named regions holding the largest share of the lead SNP's own significant voxels (AAL3; MUSE subcortical; JHU ICBM white-matter atlas) and its left/right balance. Regions below 1% of the footprint are not listed. Atlas classes assign voxels at the brain surface to cortex, so these shares differ from the CSF, gray-matter and white-matter tissue classes used in the text.
ind. sig. SNPs, independent significant SNPs. Footprint: number of study-wide significant voxels of the lead SNP in the released association table; the positive/negative split is the sign of t at those voxels. Locus-level footprint sizes are given in Table S2. Replication: the prespecified fixed-peak test of the same variant at the same voxel in the independent replication sample; all 10 loci replicate with a concordant effect direction.
Relevance to voxel intensity: I, at least one T1/T2 signal-intensity-type trait reported at the locus (tissue intensity or intensity contrast, iron content by R2\* or quantitative susceptibility mapping, myelin, magnetization transfer, or white-matter hyperintensity); S, brain-imaging traits of structure, morphometry or diffusion only; B, brain-related non-imaging traits only (disorders, cognition and behavior). Traits were classified from the reported trait name together with its EFO mapped term.
GWAS Catalog associations: associations with P ≤ 5 × 10<sup>−8</sup> at a variant inside the locus interval. The number of traits reported for the lead SNP itself is given first. Up to two brain-imaging traits, one brain-related non-imaging trait and the most frequently reported non-brain trait are then listed, each with the study reporting the smallest P value; at loci flagged I, an intensity-type trait is always shown. Bracketed labels give the trait class. The total number of traits and studies at the locus is given last. † reported for the lead SNP itself; ‡ reported for a variant in LD with the lead (r<sup>2</sup> ≥ 0.6, FUMA candidate SNP); § reported for another variant inside the interval. Three lead SNPs (rs2286571, rs17323863 and rs10031417) have no GWAS Catalog entry of their own.

The strongest association of Brain2M had the smallest footprint among the ten strongest loci (Table 1). At 17q23.3, rs2286571, a variant of CYB561, reached −log₁₀P = 394.4 at its peak voxel, where each copy of the G allele raised relative T1-weighted intensity by 0.39 SD and the variant explained 5.3% of the residual variance. The association was significant at only 109 voxels, all positive, forming a bilaterally symmetric pattern in the dorsal pons at the floor of the fourth ventricle (Figures 3A and 3B). In the Brainstem Navigator atlas,^57,58^ 18% of these voxels lay within the locus coeruleus, covering 80% of the nucleus (20 of 25 atlas voxels), and 32% lay within the medial parabrachial nuclei; the peak voxel was 1 mm from the locus coeruleus. The signal was carried mainly by tissue brightness (−log₁₀P = 412.9 at this locus, against 120.5 for boundary shape). The locus coeruleus is the brain’s main source of norepinephrine,^59^ and its signal on neuromelanin-sensitive T1-weighted MRI has been attributed to neuromelanin in its pigmented neurons^60,61^ and is heritable (twin heritability of 0.48).^62^ The localization is consistent with the function of the gene: CYB561 regenerates the intravesicular ascorbate required by dopamine β-hydroxylase for norepinephrine synthesis, and biallelic loss-of-function mutations cause a syndrome in which plasma norepinephrine is undetectable while dopamine is normal.^63–65^ In the Human Protein Atlas, CYB561 expression in the human pons was highest in the locus coeruleus (274.7 nTPM, against at most 44.7 in the 28 other pontine subregions),^66^ and CYB561 is among the marker genes of noradrenergic neurons isolated from the rat locus coeruleus.^67^ rs2286571 is also an eQTL for CYB561 in eight GTEx brain tissues (cortex, P = 1.0 × 10⁻¹³),^68^ although not the strongest one in the region. The association replicated at the same voxel in held-out UK Biobank participants (−log₁₀P = 310.4; 0.35 SD per G allele) and in ADNI (z = 5.49, one-sided P = 2.0 × 10⁻⁸; 10,594 scans from 2,137 participants), despite different scanners and acquisition protocols and an older, clinically mixed sample. Variants in linkage disequilibrium with rs2286571 have been reported for cortical folding, insomnia and height (Table 1), but not specifically for brainstem structure or intensity. Consistent with this, rs2286571 reached genome-wide significance for no BIG40 phenotype (smallest P = 1.2 × 10⁻⁷, for a resting-state connectivity edge), and no BIG40 brainstem volume was associated at P < 0.01.^3^ Our voxel-wise VBM scan, by contrast, identified an overlapping locus. An effect confined to about 0.1 cm³ can thus be resolved by voxel-wise scans yet be missed by regional phenotypes.

**Figure 3.**
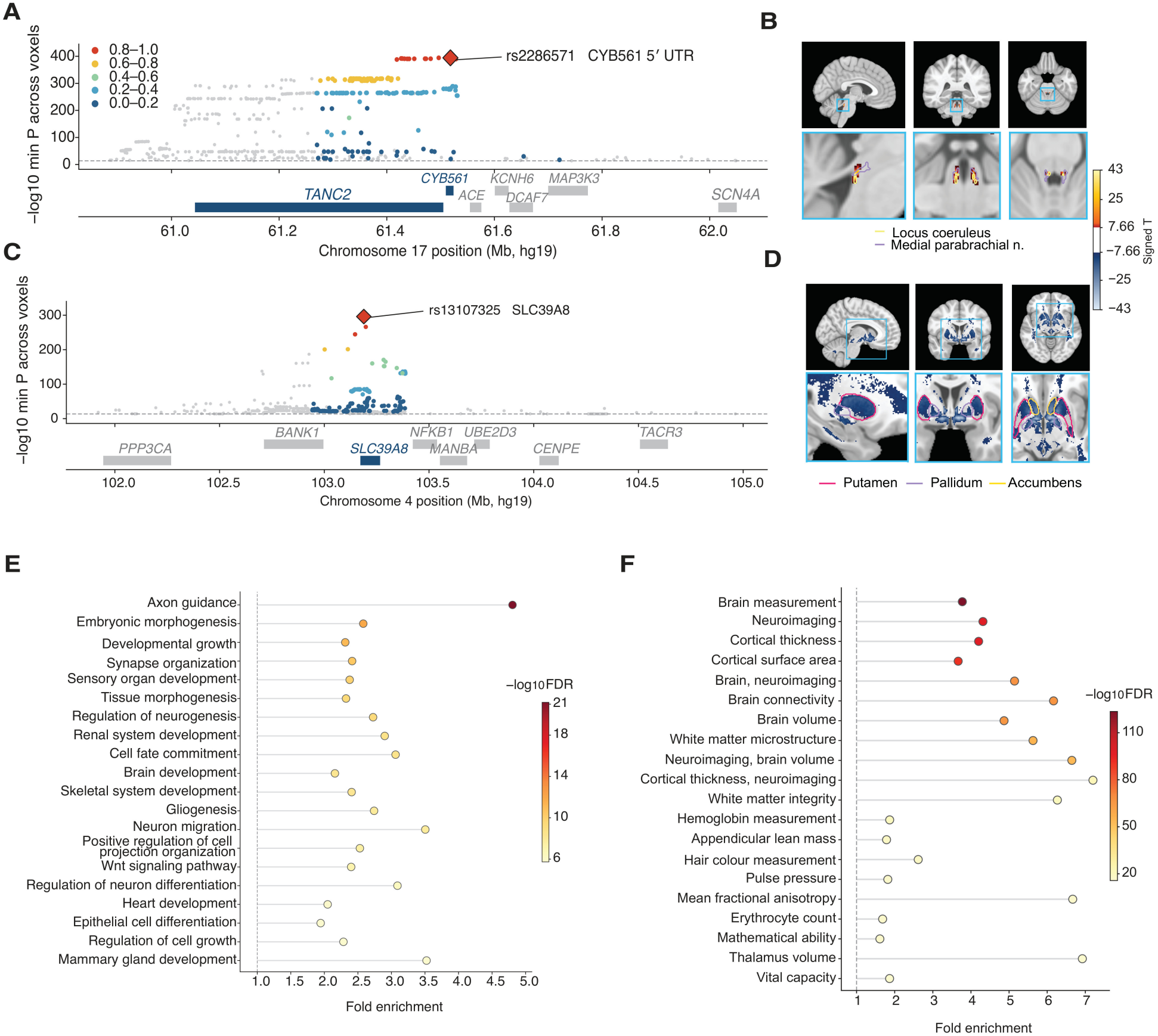
Lead SNPs localize to specific structures, and mapped genes are enriched for brain-related functions. **(A)** Regional plot at 17q23.3. Diamond, rs2286571, a CYB561 5′ UTR variant (−log_10_ P = 394.4); color, LD r^2^ with the lead SNP (1000 Genomes EUR); gray, no estimate. **(B)** Signed voxel-wise t for rs2286571. Top, whole-brain sagittal, coronal, and axial views with the inset boxed; bottom, magnified insets. Only voxels passing the voxel-level threshold are shown; color bar shared with (D). Outlines, locus coeruleus and medial parabrachial nuclei (Brainstem Navigator). **(C)** As in (A), for 4q24: rs13107325, the SLC39A8 p.Ala391Thr variant (−log_10_ P = 296.1). **(D)** As in (B), for rs13107325. **(E and F)** Enrichment of the 1,052 positionally and eQTL-mapped genes among GO biological processes (E) and GWAS Catalog traits (F); the 20 most significant terms by FDR. x axis, fold enrichment; color, −log_10_ FDR on independent scales. Labels in (F) name the collapsed term groups.

By contrast, rs13107325, the *SLC39A8* p.Ala391Thr missense variant, was associated with 100,531 voxels, most prominently in the putamen, pallidum, and nucleus accumbens (−log₁₀P = 296.1; Figures 3C and 3D). Effects were negative in 99.89% of significant voxels. *SLC39A8* encodes the divalent metal transporter ZIP8, and the p.Ala391Thr substitution reduces transporter activity.^69^ The variant has previously been associated with putamen morphology, nucleus accumbens volume, and metal-sensitive MRI contrasts, consistent with a basal ganglia pattern.^1,70,71^ Two of the strongest associations in the scan thus differ 922-fold in footprint size, the *CYB561* signal confined to the dorsal pons and the *SLC39A8* signal spread across subcortical structures.

The SNP T-maps were strongly spatially structured; across the 60,674 SNP maps (Figure S6A; STAR Methods), mean Moran’s I reached 0.687, compared with 2.09 × 10⁻⁷ after random permutation of voxel positions. T-map similarity declined sharply with genomic distance: across 130,682,345 within-chromosome variant pairs, mean absolute spatial correlation fell from 0.635 for variants within 1 Mb to between 0.050 and 0.073 at greater distances (Figure S6B). Variant pairs from the same discovery locus had a mean absolute map correlation of 0.657, against 0.057 for pairs from different loci (Figure S6C).

To explore the spatial patterns shared across different significant variants, we decomposed the 60,674 maps into 30 principal components. In white matter, absolute PC1 weights tracked the FMRIB58 fractional anisotropy template^72^ (Spearman ρ = 0.675; Holm-adjusted P = 0.0002). In cortex, PC1 weights correlated with dopamine transporter, serotonin transporter, and NMDA receptor distributions (Pearson r = 0.695, 0.627, and 0.537; global BH q = 0.0169),^31,73,74^ and held at 100-parcel resolution (Figures S6D, S6E and S7). The first component of the SNP T-maps therefore follows white-matter microstructure and cortical neurochemistry measured in independent data. Across all 4,560 secondary comparisons, 40 passed global Benjamini-Hochberg correction (q < 0.05): 23 with receptor and transporter maps, 10 with Neurosynth cognitive-term maps and 7 with white-matter FA. No Yeo network comparison passed, and the second prespecified hypothesis, correspondence of PC3 with the somatomotor network, was not supported (r = 0.220, spatial P = 0.28).

To explore the function of identified loci, we used positional and brain-eQTL mapping, which assigned 1,052 protein-coding genes to the loci (Table S3), and these genes were enriched for neurodevelopmental processes. Over-representation analysis^75^ identified axon guidance (4.8-fold enrichment; FDR = 6.7 × 10^−22^), synapse organization, neurogenesis, brain development, gliogenesis, neuron migration and Wnt signaling (Figure 3E). Among GWAS traits, enrichment was strongest for brain measurement (3.8-fold; FDR = 2.5 × 10^−124^), cortical thickness and surface area, brain connectivity, brain volume and white-matter microstructure (Figure 3F; Table S4).

### Brain2M localizes associations of previously reported trait loci

We compared Brain2M with the BIG40 resource^3^, which reports region-level GWAS of 3,935 imaging-derived phenotypes from the same UK Biobank images. We counted a reported locus as overlapping when one of its lead variants lay within 250 kb of a Brain2M locus interval (STAR Methods). For the 84 BIG40 phenotypes that, like Brain2M, measure T1 intensity (mean T1 intensity of 18 FreeSurfer-segmented structures and gray-white intensity contrast in 66 cortical regions), 25 of the 40 reported loci (62.5%) overlapped Brain2M loci. Of the 247 loci that BIG40 reported across all 3,935 phenotypes, 162 (65.6%) lay within 250 kb of a Brain2M locus, and at 134 of these the association was stronger in Brain2M (median −log₁₀ P, 23.9 versus 13.4; Wilcoxon signed-rank P = 1.7 × 10⁻¹⁶), which may reflect the larger discovery sample, the voxel-level phenotype and the selection of the minimum P across voxels. Conversely, 466 of the 618 Brain2M loci (75.4%) overlapped no BIG40 locus for any imaging phenotype (Table S5). Of the 421 Brain2M loci with a previously reported brain-imaging association, 142 overlapped a BIG40 locus and the remaining 279 were reported by other imaging studies. The overlapping loci included well-established imaging associations, such as rs6658111 at 1p33, which is associated with cortical surface area, thickness, and multivariate brain morphology;^39,76^ the EPHA3 exonic variant rs35124509 at 3p11.1, associated with cortical thickness and sulcal depth;^39^ and rs1285847 at 14q32.11, associated with white-matter hyperintensity volume.^54^

To place disease risk loci in brain anatomy, we collected genome-wide significant variants for 12 brain disorders from the GWAS Catalog^77^ and merged them into 1,796 disease-associated loci. A disease variant was linked to Brain2M if it was among the 60,674 significant variants or in LD (r² ≥ 0.6) with a pruned significant SNP (STAR Methods). This gave 107 disorder-locus links at 71 of the 618 Brain2M loci (Figure S8; Table S6). The linked loci were focal, with a median footprint of 6 voxels, and lay mostly below the cortex. Across all Brain2M loci, cortex made up 51% of the tested volume but 8% of the average footprint, whereas the brainstem and cerebellum made up 2% and 9% of the tested volume but 17% and 24% of the average footprint (Figure S8B). Overlap with Brain2M loci exceeded chance for disease loci and non-brain trait loci alike (Figure S8A; Table S7), so we interpret the links locus by locus.

Three loci illustrate the anatomical context provided by Brain2M (Figure S8C). The schizophrenia- and bipolar-associated missense variant rs13107325 in *SLC39A8*^69,78^ mapped to the basal-ganglia footprint described above. At 17q21.31, variants associated with Parkinson’s disease, Alzheimer’s disease, major depression, and schizophrenia^79–83^ fell in one Brain2M locus with a predominantly white-matter footprint. The footprint of the Parkinson’s-linked variant rs17577094 covered 2,457 voxels, 57.3% in the callosal body and 17.7% in the corticospinal tract. Variants at this locus are brain eQTLs for *MAPT, KANSL1, LRRC37A2,* and *CRHR1*. The Alzheimer’s-associated *PILRA* p.Gly78Arg variant rs1859788^84,85^ had a 45-voxel footprint immediately posterior to the third ventricle.

To relate the anatomical location of each locus to its other traits, we annotated each of the 618 loci with its previously reported GWAS Catalog associations, excluding brain-imaging studies; 439 loci had at least one (20,631 associations from 1,228 publications). We grouped these into nine trait categories covering brain disorders and behavior, bone and skull, and body shape, and labeled each significant voxel with the category that had the largest publication-weighted share among the loci associated with that voxel (Figure 4A). Voxels of cerebrospinal fluid (CSF) at the outer boundary of the brain were dominated by loci for bone mineral density (76.7% of 91,479 voxels). Cerebral white matter was dominated by loci for body size and fat distribution (79.6% of 96,810 voxels). The cerebellum and brainstem had the largest share of loci for smoking, alcohol use and sleep (21.2%).

**Figure 4.**
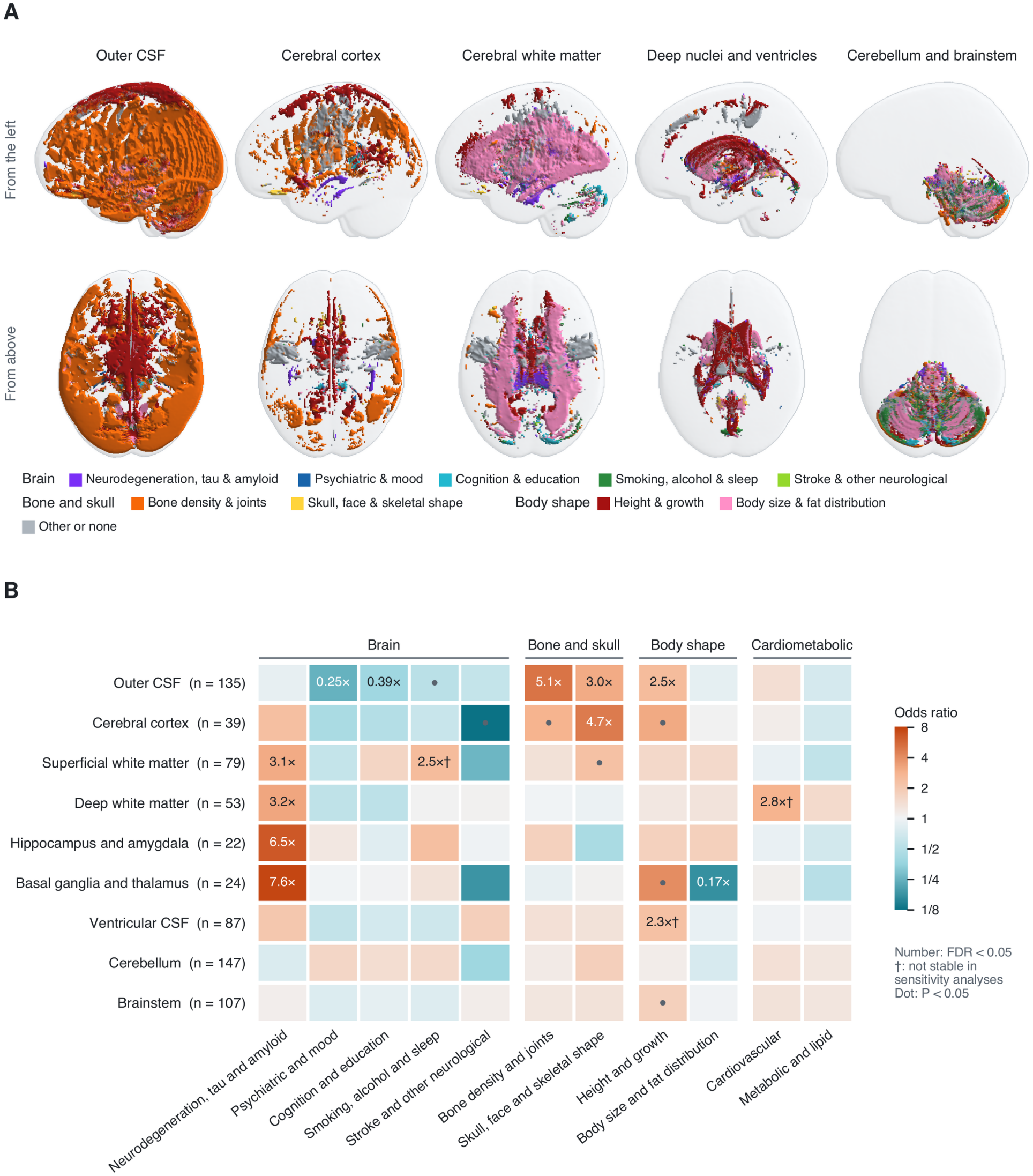
Loci associated with different parts of the brain are shared with different body-wide traits. **(A)** Significant voxels (P < 2.41 × 10⁻¹⁴), colored by the trait category with the largest publication-weighted share among the loci significant at that voxel; brain-imaging GWAS were excluded. Voxels are shown as see-through projections inside a transparent outline of the analysis mask, separately for five anatomical layers, viewed from the left (top row) and from above (bottom row; anterior up). “Other or none” marks voxels whose loci have no association in the nine categories. The 14,380 significant voxels in supratentorial gray matter outside the AAL3 regions are not shown. **(B)** Enrichment of trait categories among the loci with associations in each of nine brain compartments. Color, odds ratio from a logistic regression of trait category on compartment membership, adjusted for the number of non-imaging publications per locus (595 loci; n, loci show significant associations in the compartment). Numbers give the odds ratio where FDR < 0.05 (Benjamini-Hochberg over 99 tests); dots mark P < 0.05; †, FDR < 0.05 in no more than four of eight sensitivity analyses (Figure S10). Confidence intervals are in Table S8.

Much of this map came from two loci with very large footprints: the bone-density locus at WNT16 (83,085 voxels, 83% of them in the outer-CSF compartment) and the pleiotropic SLC39A8 locus (100,956 voxels, 75% of them in cerebral white matter). Together they covered 62.9% of significant voxels, and the organization remained after both were removed (Figure S9).

Because a voxel map weights loci by footprint size, we also tested enrichment with each locus counted once. For each of the nine brain compartments, we tested whether the loci associated with intensity there were more likely than the remaining loci to carry a given trait category, adjusting for the extent to which each locus has been studied (Figure 4B; Table S8). Of 99 compartment-trait pairs (nine compartments by 11 trait categories: the nine above plus cardiovascular and metabolic or lipid traits), 14 were significant (FDR < 0.05; 11 enrichments and 3 depletions). Loci with associations in the outer CSF were enriched for bone density and joint traits (odds ratio [OR] 5.07, 95% confidence interval [CI] 2.80-9.18), skull and skeletal shape, and height. Loci with associations in deep gray matter and white matter were instead enriched for neurodegenerative traits, a category that combines Alzheimer’s disease, Parkinson’s disease and related diagnoses with tau and amyloid measures (OR 3.06 to 7.55 across the basal ganglia and thalamus, hippocampus and amygdala, and deep and superficial white matter).

The four neurodegenerative enrichments arose from the same 21 loci, seven of which were associated with intensity in three or all four compartments, including the *MAPT* region at 17q21.31 and the *GMNC* locus associated with CSF tau. Taken together, the four compartments held 21 of 117 loci with a neurodegenerative trait (OR 3.26, 1.63-6.55; P = 8.8 × 10⁻⁴). This enrichment was driven mainly by tau and amyloid biomarkers: 11 of the 21 loci were associated only with these measures, and when the analysis was restricted to clinical diagnoses of neurodegenerative disease, the enrichment was weaker and not significant (OR 1.54, 0.62-3.84). Thirteen of the 14 associations remained significant without WNT16 and SLC39A8, and ten were stable across all eight sensitivity analyses of the compartment definitions (Figure S10). The corresponding map of previously reported brain-imaging phenotypes is shown in Figure S11. The enrichments thus link loci with outer-brain footprints to skeletal and stature traits, and loci with deep gray- and white-matter footprints to tau and amyloid measures.

### The same allele is associated with opposite intensity changes within one atlas region

Region-level phenotypes assume that a variant shifts a whole region in one direction, so that effects of opposite sign within a region are missed on averaging. In every AAL3 gray-matter and JHU white-matter region with at least 100 tested voxels, we searched for variants with significant associations in both directions within the same parcel, requiring at least 20 significant voxels per direction and at least 10% of the footprint in the minority direction (STAR Methods). In total, 1,927 variant-parcel pairs met these criteria, involving 1,031 variants at 20 loci on 14 chromosomes, across 33 gray-matter parcels (Figure 5A; Table S9).

**Figure 5.**
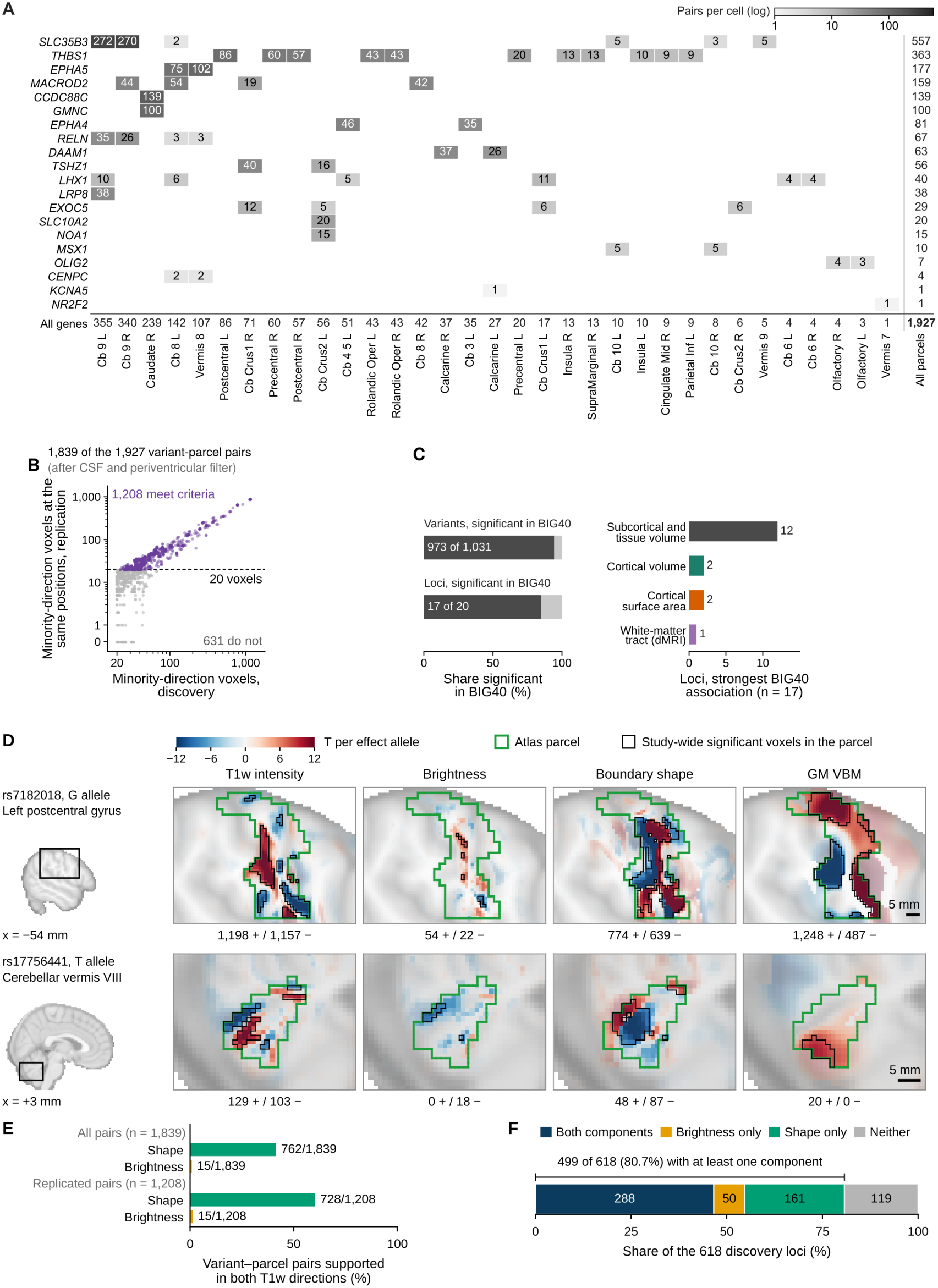
The same allele is associated with opposite intensity changes within one atlas region. **(A)** Variant-parcel pairs with at least 20 significant voxels in each direction and at least 10% of the footprint in the minority direction (n = 1,927), by AAL3 gray-matter parcel (columns) and by the protein-coding gene nearest the locus lead SNP (rows; 20 loci). Numbers, pairs per cell. **(B)** Replication of the screen: minority-direction voxel count at discovery against the count at the same positions in the held-out sample, for the 1,839 pairs remaining after exclusion of CSF and periventricular voxels; purple, the 1,208 pairs (65.7%) that met the same criteria; dashed line, 20 voxels. **(C)** Variants (973 of 1,031) and loci (17 of 20) with a BIG40 association, and the phenotype class of the strongest BIG40 association at each locus. **(D)** rs7182018 in the left postcentral gyrus (G allele; MNI x = −54 mm) and rs17756441 in cerebellar vermis lobule VIII (T allele; x = +3 mm) on one 1-mm sagittal section, for relative T1-weighted (T1w) intensity, tissue brightness, boundary shape and Jacobian-modulated gray-matter (GM) volume (6-mm FWHM). Color, unthresholded signed T per effect allele; green outlines, AAL3 parcel; black outlines, study-wide significant voxels of each scan in the parcel; numbers, positive and negative significant voxels within the T1w footprint. The sign of boundary shape follows the local boundary normal. Black boxes on the whole-brain sections, enlarged fields; scale bars, 5 mm. **(E)** Fraction of variant-parcel pairs with significant brightness or shape associations in both the positive and the negative T1w voxel sets, for all filtered pairs and for pairs replicated in the UK Biobank held-out sample. **(F)** The 618 discovery loci classified by brightness and shape associations. Significance, P < 2.41 × 10^−14^; discovery, n = 33,417; replication, n = 33,098; component and VBM analyses, n = 32,959 and 33,318.

The most significant example was rs7182018 in the left postcentral gyrus. Within this single parcel, the G allele was associated with higher normalized intensity at 1,198 voxels and lower intensity at 1,157 (Figure S12A). The voxels formed several interleaved patches, and signed averaging across the footprint removed almost all of the signal: mean beta was 0.0047 against a mean absolute beta of 0.144, a cancellation index of 0.967. A regional phenotype reports one value for the same territory: in BIG40, the same variant is associated with the volume of the left postcentral region, at +0.33 SD per allele (Figure S12B). In mean T1 images of discovery participants grouped by genotype, the two patches changed in opposite directions with G dosage (Figure S13; Video S1).

At the same discovery-defined positions in the held-out sample, 1,061 positive and 865 negative associations reached study-wide significance, all in their discovery direction (Table S10). Two cerebellar cases replicated in both directions in the same way: rs17756441 in vermis lobule VIII and rs72831708 in left cerebellar lobule IX (Figures S12D–S12I).

The opposite effects also occurred in the subcortical gray matter. In the right caudate, two unlinked variants showed mirror-image patterns along the axis from the ventricular wall to the core of the nucleus (Figure S12C). rs4308324 at *GMNC* was associated with higher intensity next to the ventricle and lower intensity deeper in the caudate (495 positive and 181 negative voxels), whereas rs1285847 at *CCDC88C* showed the reverse (146 positive and 280 negative voxels). Neither variant reached the BIG40 significance threshold for right caudate volume (P = 0.005 and 0.001).

Across the full screen, 1,839 of the 1,927 pairs survived the anatomical filter, and 1,208 of these (65.7%) met the same bidirectional criteria in the held-out sample, spanning 683 variants, 30 parcels and 11 chromosomes (Figure 5B; Table S9). Across the 1,839 variant-parcel pairs, all 236,391 variant-voxel pairs significant in both samples agreed in direction. Because many pairs involve linked variants in the same parcel, they correspond to 43 distinct combinations of 1-Mb genomic region and parcel. Opposite effects of one allele within a parcel are therefore reproducible.

Regional GWAS had detected most of these loci, but only as one signed value per region: 973 of the 1,031 variants in the screen were significant for at least one BIG40 imaging-derived phenotype, as were 17 of the 20 loci, most often for a subcortical or tissue volume (12 loci; Figure 5C).

### T1 intensity associations combine tissue brightness with local morphology and are robust to intensity normalization

Voxel intensity after spatial normalization combines tissue contrast with residual differences in shape, and a displaced tissue boundary produces opposite effects at neighboring voxels. To separate the two, in 32,959 participants we repeated the analysis after surface-guided registration and decomposed the phenotype into tissue-fraction-adjusted brightness and boundary-normal shape, each tested voxel-wise (Figure S14A). We also ran voxel-wise GWAS of Jacobian-modulated gray-matter, white-matter and CSF partial volumes, the phenotypes of voxel-based morphometry (VBM; STAR Methods).

At the rs7182018 footprint in the left postcentral gyrus, the two components were clearly distinguished (Figure 5D). Of the 2,355 voxels with a T1 association, 1,413 had a significant boundary-shape association and 76 a significant brightness association. In the genome-wide gray-matter VBM scan (6-mm FWHM), rs7182018 was significant at 1,735 of these voxels. At all 820 of these voxels where the G allele lowered T1 intensity, it increased gray matter, whereas the voxels with higher T1 intensity were split between gray-matter increases (428) and decreases (487). Lower intensity at these positions therefore accompanies more gray matter, as expected from a displaced gray-white boundary, rather than tissue loss. Statistics at each position are given in Table S10. A second case, rs17756441 in cerebellar vermis lobule VIII, gave a similar split between the components (Figure 5D): of its 232 significant voxels (129 positive and 103 negative), 135 had a significant boundary-shape association and 18 a significant brightness association, whereas GM VBM was significant at only 20 of them.

The boundary-shape component had significant associations in both the positive and the negative T1 voxel sets in 762 of the 1,839 filtered pairs (41.4%) and in 728 of the 1,208 replicated pairs (60.3%), whereas tissue brightness did so in 15 (Figure 5E). By locus, 15 of the 20 loci had at least one replicated pair, and 9 of these had shape support in both directions within a replicated pair. Within-parcel sign changes thus mainly reflect genetic effects on the position of local tissue boundaries, such as a sulcal bank.

Across the 618 loci, 288 were supported by both components, 50 by brightness alone and 161 by shape alone, so that 499 loci (80.7%) had an association with at least one component in the same genomic region (Figure 5F). At the remaining 119 loci, the reconstructed statistics matched the originals (median ratio of signed T, 0.972; Figure S14B), and their effects were shared among brightness, shape and a residual term (Figure S14C). A combined test of the two components detected 64 of these 119 regions (Figures S14D and S15).

The VBM scan identified 466 morphometric loci (Table S16; unrelated to the 466 Brain2M loci without a BIG40 counterpart), of which 333 (71.5%) overlapped a Brain2M locus, whereas only 335 of the 618 Brain2M loci (54.2%) overlapped a VBM locus (Figure S16A). Overlap followed component support: it was 76.4% for loci supported by both components, 43.5% for shape-only loci, 30.0% for brightness-only loci and 25.2% for loci supported by neither. Nearly half of the Brain2M loci thus have no counterpart in tissue-volume morphometry of the same images.

To test whether the associations depend on how each image is scaled, we re-estimated, in 31,369 discovery participants, the effect of each locus lead SNP at its peak voxel under six alternatives to global-median scaling (STAR Methods). Standardized effects were nearly unchanged (Pearson r with the global-median estimates, 0.995 to 0.9997), and all 618 effects kept their direction under every method (Figures S16B and S16C). The scaling reference itself was heritable (SNP h^2^ of the log whole-brain median, 0.156; 95% CI, 0.123 to 0.189; permutation P = 4.9 × 10^−4^), and five of the 618 lead SNPs, including those at *SLC39A8* and *WNT16*, were associated with it (Figures S16D and S16E), so the maps describe relative T1-weighted intensity.

### Associations replicate in held-out UK Biobank participants and in ADNI

We tested replication in 33,098 held-out UK Biobank participants, with one test per discovery locus fixed before the replication sample was examined: the lead SNP at the voxel of its discovery minimum P, with no variant, voxel or threshold reselected. Of the 618 tests, 576 (93.2%) replicated with concordant direction at P < 0.05/618, and 617 (99.8%) were direction-concordant (Figure 6A; Table S11). Discovery and replication effect sizes correlated at r = 0.973. The replication rate rose with discovery strength, from 80.4% in the weakest discovery stratum to 100% above −log10 P = 20 (Figure 6B). Effects were smaller in replication (regression slope 0.811), as expected when the discovery estimate is taken at the voxel that minimizes P across 2,075,298 positions.

**Figure 6.**
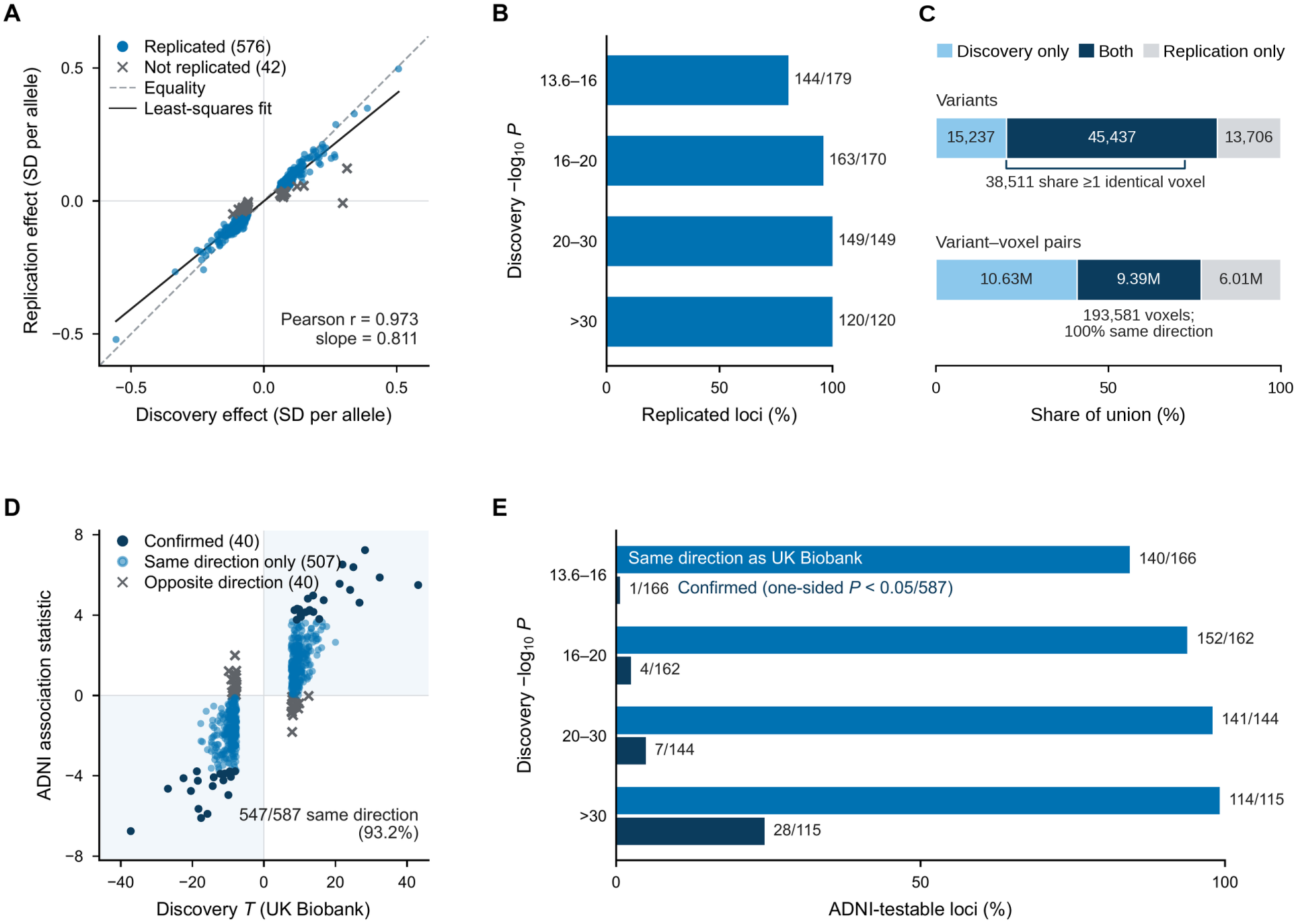
Associations replicate in held-out UK Biobank participants and in ADNI. **(A)** Discovery versus replication allele-aligned effects (SD per allele) for the 618 significant loci, one lead SNP per locus at its discovery minimum-P voxel, in 33,417 discovery and 33,098 replication participants. Blue circles, the 576 tests meeting direction concordance and P < 0.05/618; gray crosses, the remaining 42. **(B)** Percentage of loci replicated by discovery significance. **(C)** Overlap of significant results between the discovery and replication samples, counted by variant and by variant-voxel pair. **(D)** ADNI association statistic against UK Biobank discovery T for the 587 loci testable at their UK Biobank peak voxel. Dark circles, the 40 loci confirmed at one-sided P < 0.05/587 in the UK Biobank direction; light circles, the 507 with the same direction only; crosses, the 40 with the opposite direction; shading, quadrants of concordant direction. **(E)** Percentage of ADNI-testable loci with the UK Biobank direction (upper bars) and confirmed (lower bars) by discovery strength; labels, counts.

An independent genome-wide scan of the replication sample, which did not use the discovery peaks, identified 581 clumped loci and overlapped 480 of the 618 discovery loci (77.7%), 470 (76.1%) with LD support for a shared signal. At the level of individual associations, the two scans shared 9,386,285 exactly matched significant variant-voxel pairs across 193,581 voxels, all of which agreed in allele-aligned direction (Figure 6C).

To test whether the associations generalize to other scanners and samples, we used the Alzheimer’s Disease Neuroimaging Initiative (ADNI) cohort, in which 587 of the 618 loci were testable at their UK Biobank, using 577 exact lead SNPs and 10 high-LD proxies, with the effect direction fixed by discovery. The ADNI effect had the UK Biobank direction at 547 loci (93.2%), and 40 loci were individually confirmed at a P-value below 0.05/587 (Figures 6D and 6E; Table S12). Loci from the brightness and shape scans were also confirmed in ADNI (30 of 370 and 51 of 535 testable loci; Figure S14E; Table S12). Given the size of the ADNI sample, about 74 loci would be expected to be confirmed if effects were as large as in UK Biobank; the observed effects were about 77% of that size (95% CI, 73 to 82%).

### A pooled analysis of 66,515 participants identifies 1,162 loci

Finally, we analyzed the discovery and replication samples jointly (n = 66,515; STAR Methods). At the same study-wide threshold, the pooled scan identified 112,634,569 significant variant-voxel associations involving 181,104 variants and 644,417 voxels. With the locus definition of the discovery scan, the number of lead SNPs rose from 1,025 to 2,834 and the number of loci from 618 to 1,162 (Table S13). Pooled loci overlapped 616 of the 618 discovery loci. At the discovery lead SNP and peak voxel, 602 of the 618 associations (97.4%) remained study-wide significant in the pooled sample.

## DISCUSSION

Brain2M maps common-variant effects on T1-weighted MRI intensity at 1-mm voxel resolution. At this scale, the typical genetic effect is focal. The median significant variant occupies 0.13% of an average anatomical parcel, and 466 of the 618 Brain2M loci (75.4%) overlapped no reported BIG40 imaging locus in the same cohort. The effects are also anatomically specific. Each locus has a characteristic, reproducible footprint, and footprints of different loci are no more similar than those of unlinked variants. Footprints range from a small region of the dorsal pons to much of the basal ganglia, and their borders often cross atlas boundaries.

The within-parcel analysis reveals the information that regional averaging discards. In 1,208 reproducible variant-parcel combinations, one allele was associated with higher intensity at some voxels and lower intensity at others within a single anatomical parcel. For rs7182018 in the left postcentral gyrus, signed averaging reduced a mean absolute voxel-level effect of 0.144 to 0.0047. Most of these patterns followed the boundary-shape component rather than tissue brightness, consistent with genetic effects on the position of local tissue boundaries. Regional GWAS of the same images detected 17 of the 20 loci involved, but as one signed value per region. A single regional value records neither where in the region an effect lies nor its direction at each location; the voxel-level maps record both.

SNP T-maps carry information beyond locus-level statistics. Map similarity declined with genomic distance and was greater among variants from the same genomic region than among variants from different loci (mean absolute map correlation, 0.657 versus 0.057), indicating that genomic origin strongly organizes the maps. The dominant axis of variation among the 60,674 SNP T-maps aligned with independently measured microstructural and neurochemical brain architecture under spatial null models. Individual loci matched the biology of their genes: *CYB561*’s footprint covered most of the locus coeruleus,^63,64^ and *SLC39A8* mapped across the basal ganglia.^69^ The two loci differed 922-fold in spatial extent at comparable peak significance, so association strength and anatomical breadth are separate properties of a genetic effect.

T1-weighted intensity reflects several biological and anatomical properties at once. In the decomposition analysis, pooled signed effect shares at the 119 loci supported by neither component alone were 21.1% for tissue brightness, 38.6% for boundary shape, and 40.3% for a residual component (Figure S14C), indicating that the Brain2M phenotype combines image contrast and morphology. The associations persisted under an alternative registration, with an independently constructed phenotype, and in an independently acquired cohort. Loci associated with intensity at the outer boundary of the brain are shared with bone density, skull shape and height, so part of the signal there likely reflects the skull and its development. We used normalized intensity to preserve T1 contrast, which carries information on myelin and iron, and the lead associations were robust to six alternative normalizations. The whole-brain median used for scaling was itself heritable (h^2^ = 0.156) and associated with five lead SNPs, so the maps describe relative rather than absolute T1-weighted intensity. In modulated voxel-based morphometry of the same participants, 54.2% of Brain2M loci overlapped a tissue-volume locus, so voxel intensity carries genetic signal beyond local tissue volume.

Brain2M is designed as a variant-to-space resource. At 71 loci, published risk variants for brain disorders could be assigned a spatial footprint, and 51 of these loci also carried coding or brain-eQTL evidence (Table S6). At 17q21.31, disease association, regulatory effects on *MAPT* and neighboring genes, and a white-matter footprint can be read in one coordinate system. Loci associated with intensity in deep nuclei and white matter were enriched for tau and amyloid measures, although CSF tau levels themselves vary with ventricular size.

Brain2M represents a genetic effect on the brain as one spatial map per variant, where a conventional GWAS reports one statistic per locus. These maps allow direct comparison of where two variants are associated, whether a locus is focal or diffuse, and whether an allele has a single direction of effect throughout a region. The same approach can be applied to other MRI contrasts, longitudinal imaging, and more diverse populations. Combining the maps with brain eQTL, chromatin-interaction, and spatial-transcriptomic resources^86,87^ would help connect spatial associations to mechanisms.

### Limitations of the study

Brain2M was developed from an MRI contrast in UK Biobank participants of European genetic ancestry. Relative T1-weighted intensity reflects both tissue contrast and local morphology, so a voxel footprint shows where an association occurs while leaving the underlying tissue property unresolved. The spatial correspondence between the shape component and opposing associations within a parcel is consistent with a contribution from tissue-boundary displacement. At six replicated loci, including the two in the right caudate, the sign reversals were not explained by either component, so mechanisms other than boundary displacement may contribute. Correction across 2,075,298 voxels limits sensitivity to smaller effects, and 40 of 587 testable loci replicated in the smaller ADNI cohort (**Figures 6D and 6E**). Genomic proximity and brain eQTLs nominate candidate genes whose causal roles remain to be established.

Extending voxel-wise GWAS to other MRI modalities in a common anatomical space would show where genetic associations recur across modalities and where each modality adds information. These maps could also guide the construction of polygenic risk scores by prioritizing variants associated with imaging features in disease-relevant brain regions. Testing these scores across diseases in independent cohorts would establish whether the spatial information contributes to risk prediction.

## RESOURCE AVAILABILITY

## Lead contact

- Requests for further information and resources should be directed to and will be fulfilled by the lead contact, Degui Zhi.

## Materials availability

- This study did not generate new unique reagents.

## Data and code availability

- Voxel-wise GWAS summary statistics, per-variant signed whole-brain T-maps, the voxel-level SNP-heritability atlas and the heritability-informed parcellation will be deposited at Mendeley Data and made publicly available as of the date of publication; the DOIs will be listed in the key resources table. Genome-wide significant associations are also available for browsing at www.Brain2M.com. UK Biobank data are available to approved investigators through the UK Biobank Access Management System (this work used application 24247), and ADNI data through the ADNI Data Sharing and Publications Committee at adni.loni.usc.edu.
- All original code will be deposited at Zenodo and made publicly available as of the date of publication; the archived DOI will be listed in the key resources table. Development history remains at github.com/ZhiGroup/Voxelbased_GWAS.
- Any additional information required to reanalyze the data reported in this paper is available from the lead contact upon request.

## Data Availability

All data produced in the present work are contained in the manuscript

https://www.brain2m.com

## ACKNOWLEDGMENTS

This research was conducted using the UK Biobank resource under application number 24247. We thank the UK Biobank participants and the UK Biobank team. Data collection and sharing for the Alzheimer’s Disease Neuroimaging Initiative (ADNI) is funded by the National Institute on Aging (National Institutes of Health Grant U19AG024904). The grantee organization is the Northern California Institute for Research and Education. Data used in preparation of this article were obtained from the Alzheimer’s Disease Neuroimaging Initiative (ADNI) database (adni.loni.usc.edu). A complete listing of ADNI investigators can be found at: http://adni.loni.usc.edu/wp-content/uploads/how_to_apply/ADNI_Acknowledgement_List.pdf. This work was supported by National Institutes of Health grant U01AG068057, National Institute on Aging U01AG070112, and R01AG081398.

## AUTHOR CONTRIBUTIONS

Conceptualization, X.Z., Z.X., and D.Z.; methodology, X.Z., Z.X. and D.Z.; software, X.Z., Z.X., and S.M.S.I.; formal analysis, X.Z. and Z.X.; investigation, X.Z., Z.X., S.M.S.I., T.X. and D.Z.; resources, L.-S.W., P.T., H.C., S.J., M.F., and D.Z.; data curation, X.Z. and Z.X.; visualization, X.Z.; writing – original draft, X.Z.; writing – review & editing, all authors; supervision, D.Z.; funding acquisition, S.J., M.F., and D.Z.

## DECLARATION OF GENERATIVE AI AND AI-ASSISTED TECHNOLOGIES IN THE MANUSCRIPT PREPARATION PROCESS

During the preparation of this work, the authors used Claude to polish the text and check the internal consistency of reported numbers. After using this tool/service, the authors reviewed and edited the content as needed and take full responsibility for the content of the publication.

## SUPPLEMENTAL INFORMATION

Document S1. Figures S1–S16.

Tables S1–S16. Excel files, one per table; titles and legends are given after the STAR Methods.

Video S1. Mean T1 intensity in the left postcentral gyrus by rs7182018 genotype, related to Figure 5 and Figures S12 and S13. Each frame shows the mean median-normalized T1 image of 259 discovery participants at MNI y = −20 mm for the A/A, A/G and G/G dosage groups, with identical geometry and one gray scale, next to the fixed signed discovery footprint (orange, positive; blue, negative); the mean normalized intensity within the positive and negative voxels is given for each group. Frames compare different individuals and are not covariate-adjusted.

## STAR METHODS

### KEY RESOURCES TABLE

| REAGENT or RESOURCE | SOURCE |
|---|---|
| **Deposited data** |  |
| Voxel-level SNP-heritability atlas | www.Brain2M.com |
| Heritability-informed parcellation (83 GM, 37 WM parcels) | www.Brain2M.com |
| Significant associations, browsable | www.Brain2M.com |
| UK Biobank imaging and genotype data | UK Biobank |
| ADNI imaging and genotype data | Petersen et al.<sup>88</sup> |
| HCP S1200 group-average T1w/T2w ratio | Glasser and Van Essen<sup>26</sup>; Van Essen et al.<sup>35</sup> |
| FMRIB58 FA template | FSL |
| PET/SPECT receptor and transporter maps (19 maps) | Hansen et al.<sup>73</sup> |
| Neurosynth cognitive-term maps (124 terms) | Yarkoni et al.<sup>89</sup> |
| Schaefer 100/400-parcel atlas | Schaefer et al.<sup>31</sup> |
| Yeo 7/17-network parcellation | Yeo et al.<sup>33</sup> |
| REAGENT or RESOURCE | SOURCE |
| AAL3 atlas | Rolls et al.<sup>30</sup> |
| JHU ICBM-DTI-81 white-matter atlas | Mori et al.<sup>34</sup> |
| MUSE atlas | Doshi et al.<sup>32</sup> |
| GWAS Catalog full association download (release 2026-11-19) | Sollis et al.<sup>77</sup> |
| Harvard-Oxford cortical and subcortical atlases | Desikan et al.<sup>90</sup> |
| Juelich histological atlas | Eickhoff et al.<sup>91</sup> |
| 1000 Genomes Phase 3 EUR reference panel | 1000 Genomes Project Consortium et al.<sup>92</sup> |
| Human Protein Atlas brain RNA-seq, CYB561 (accessed 22 December 2026) | Sjöstedt et al.<sup>66</sup>; https://www.proteinatlas.org/ENSG00000008283-CYB561/brain/pons |
| GTEx v8 single-tissue cis-eQTLs | GTEx Consortium<sup>68</sup>; https://gtexportal.org |
| BIG40 PheWeb server (33k release) | Smith et al.<sup>3</sup>; https://open.oxcin.ox.ac.uk/ukbiobank/big40/pheweb33k |
| Brainstem Navigator v1.0 | García-Gomar et al.<sup>57</sup>; Singh et al.<sup>58</sup>; https://www.nitrc.org/projects/brainstemnavig |
| **Software and algorithms** |  |
| TorchGWAS | Zhao et al.<sup>27</sup> |
| Analysis code for this study | github.com/ZhiGroup/Voxelbased_GWAS |
| FSL 6.0 (BET, FAST, FLIRT, FNIRT) | Jenkinson et al.<sup>93</sup>; Jenkinson et al.<sup>94</sup>; Smith<sup>95</sup>; Zhang et al.<sup>96</sup> |
| PLINK 2.0 | Chang et al.<sup>97</sup> |
| GCTA (HE regression, GRM) | Yang et al.<sup>98</sup> |
| KING | Manichaikul et al.<sup>99</sup> |
| FUMA v1.8.2 (SNP2GENE) | Watanabe et al.<sup>100</sup> |
| ANNOVAR 2017-07-17 | Wang et al.<sup>101</sup> |
| ToppGene Suite (ToppFun) | Chen et al.<sup>75</sup> |
| GIANT parcellation framework | Bao et al.<sup>28</sup> |
| neuromaps | Markello et al.<sup>74</sup> |
| nilearn 0.14.1 | Abraham et al.<sup>102</sup> |
| BrainSMASH | Burt et al.<sup>103</sup> |
| scikit-learn | Pedregosa et al.<sup>104</sup> |

### EXPERIMENTAL MODEL AND STUDY PARTICIPANT DETAILS

#### UK Biobank participants

Analyses used UK Biobank participants of European genetic ancestry with both T1-weighted structural MRI and imputed genotypes.^105,106^ Participants were aged 40-80 years and 52.6% were female; sex was determined from genotype. After image and genotype quality control, 66,515 participants were included. The discovery cohort comprised 33,417 participants with available structural MRI, genotype and covariate data. An independent replication cohort of 33,098 participants was selected from a subsequent imaging release; participants who overlapped with the discovery cohort, or whose estimated kinship coefficient with any discovery participant exceeded 0.0442, were excluded using KING-based relatedness estimates. The registration-sensitivity analysis used the 32,959 discovery participants with successful surface-guided registration, of whom 10,199 completed image reconstruction. Secondary analysis of these de-identified data was approved by the UTHealth Committee for the Protection of Human Subjects (HSC-SBMI-20-1323) and conducted under UK Biobank application 24247. UK Biobank has approval from the North West Multi-centre Research Ethics Committee (21/NW/0157), and all participants gave written informed consent.

#### ADNI participants

External replication was performed using data from the Alzheimer’s Disease Neuroimaging Initiative (ADNI)^88^ under the ADNI data-use agreement. The replication analyses included 10,594 T1-weighted MRI scans from 2,137 participants for FNIRT intensity and 10,682 scans from 2,139 participants for both tissue brightness and boundary shape, all with matched genotype data. Data used in the preparation of this article were obtained from the ADNI database (adni.loni.usc.edu). The ADNI was launched in 2003 as a public–private partnership, led by Principal Investigator Michael W. Weiner, MD. The primary goal of ADNI has been to test whether serial magnetic resonance imaging, positron emission tomography, other biological markers, and clinical and neuropsychological assessment can be combined to measure the progression of mild cognitive impairment and early Alzheimer’s disease. ADNI was approved by the institutional review board of each participating site, and written informed consent was obtained from all participants or their authorized representatives. Replication associations at prespecified SNP-voxel pairs were evaluated using an exact linear mixed-model score test, with a kinship-based covariance structure accounting for genetic relatedness and repeated scans within participants.

## METHOD DETAILS

### Structural MRI preprocessing

We used UK Biobank preprocessed volumes that had undergone defacing, brain extraction (FSL BET) and bias-field correction (FSL FAST).^20,95,96^ Individual T1-weighted images were spatially normalized to the MNI152 standard space using the UK Biobank structural MRI processing pipeline, which combines affine registration with FMRIB’s Linear Image Registration Tool (FLIRT)^94^ and subsequent nonlinear registration with FMRIB’s Nonlinear Image Registration Tool (FNIRT). Scans below the 95th percentile of UK Biobank Data Field 25735 (inverted T1 contrast-to-noise ratio) were retained. For each participant, voxel intensities were divided by the median positive intensity across the 2,075,298 voxels within the whole-brain analysis mask. No additional spatial smoothing or Jacobian modulation was applied during primary phenotype construction. Per voxel, values more than five standard deviations from the mean of the covariate-adjusted distribution were set to missing, with the standard deviation estimated from observed values.

### Genotype quality control

We used UK Biobank v3 imputed genotypes. Participants were excluded for failed genotyping QC, excessive heterozygosity or withdrawn consent. Relatedness filtering used the kinship coefficients provided by UK Biobank, with a threshold of 0.0442, corresponding to third-degree relatives or closer.^99^ Variants were excluded for minor allele frequency below 1%, imputation INFO below 0.8, or Hardy-Weinberg equilibrium P < 1 × 10^−7^, leaving 8,931,083 variants.

### Voxel-wise association testing

Association testing was performed using TorchGWAS, a GPU-accelerated additive linear model implementation. The primary model adjusted for age, sex, age², age-by-sex interaction, genotyping array, the first 20 genetic principal components, imaging center, scan date or imaging batch, and intracranial volume (28 covariate terms). All covariates were residualized within the analyzed sample before SNP-voxel testing. The study-wide significance threshold was P < 5 × 10^−8^ / 2,075,298 = 2.41 × 10^−14^, Bonferroni correction for the number of voxels applied to the conventional genome-wide threshold. At each of the 2,075,298 voxels, the genomic inflation factor λGC was computed as the median T² over all tested variants divided by 0.4549, the median of the χ² distribution with one degree of freedom; because T statistics were stored to 0.01, λGC takes discrete values.

### Heritability estimation and parcellation

Voxel-wise SNP heritability of normalized intensity was estimated by covariate-adjusted Haseman-Elston regression using a GCTA-derived genetic relationship matrix^98^ and mapped to the 1-mm MNI grid. Regional organization was derived with the GIANT heritability-guided parcellation framework,^28^ applied separately to gray and white matter and restricted to template-defined tissue voxels with finite h^2^ and positive MUSE labels. Both fits used MUSE initialization and a 6-mm neighborhood graph, with resolution parameter gamma = 11.5 for gray matter and 6.85 for white matter; all settings are in the deposited code. Graph components below 100 voxels were left unassigned. Parcel means of h², T1w intensity and the T1w/T2w ratio were compared by Pearson correlation within each tissue class, using parcels with at least 100 valid voxels. The estimator was checked by permuting the subject labels of the genetic relationship matrix, by spatial-block resampling of tissue differences (10-, 20- and 30-mm blocks) and by removing voxels within 1, 2 or 3 mm of tissue boundaries (Figure S1). The estimates agreed with an exact Haseman-Elston calculation at 215 reference voxels (maximum absolute difference, 0.0011 standard errors).

### Atlas correspondence

Correspondence between the heritability-informed parcellation and reference atlases was quantified by adjusted mutual information (AMI), normalized by the larger of the two label entropies. Each comparison in Figure S2C used the voxels labeled by every atlas in it. White-matter parcels were compared with the published GIANT parcellation, resampled from 2 mm to 1 mm, and with the JHU ICBM-DTI-81 labels (JHU48); a 50-label version of the same atlas gave the same result (Figure S3D).

### Discoverability as a function of local heritability

Voxels were binned by their SNP heritability estimate. For each bin we computed the fraction of voxels carrying at least one association below the study-wide threshold and the mean number of associations per voxel. A logistic curve was fitted to the bin-wise discovery fractions, and its steepest-slope point is reported as the tipping point. For the stratified comparison, voxels were divided into four heritability strata, and the discovery rate of each of the three higher strata is expressed as a fold change relative to the lowest stratum.

### Spatial organization of the association landscape

Association density is the sum of −log_10_ P over significant associations at each voxel. For hemispheric symmetry, the set of voxels carrying at least one significant association was reflected through MNI x = 0 and compared with the unreflected set by the Jaccard index; the control distribution pairs each hemisphere with a randomly selected non-homologous counterpart. Regional burden was obtained by assigning each significant voxel to an AAL3 gray-matter region or a JHU white-matter label and counting associations and distinct variants per label. Tissue-class totals count associations and distinct variants over all voxels of each template tissue class.

### Spatial characterization of variant footprints

A variant’s footprint is the set of voxels passing the study-wide threshold, and its size is the number of these voxels.

### Locus definition

The significant SNPs were pruned by LD in two steps, first at r^2^ < 0.6 (pruned significant SNPs) and then at r^2^ < 0.1 (lead SNPs); LD blocks closer than 250 kb were merged, and the MHC was excluded, giving 1,025 lead SNPs and 618 discovery loci with fixed GRCh37 intervals, one lead SNP and one peak voxel each (Tables S1 and S2). LD pruning is not a conditional analysis, so lead SNPs of the same locus are not taken to be independent signals. Clumping used a local implementation of the FUMA risk-locus procedure with LD tables from UK Biobank imaging participants, restricted to single-base variants with an rsID on chromosomes 1 to 22 outside the extended MHC. FUMA annotation (below) was assigned to the 618 loci by the position of the tagging pruned significant SNP.

Previously reported associations. Associations were taken from the GWAS Catalog full association download (release 2026-11-19), restricted to associations with P ≤ 5 × 10^−8^ and matched by rsID, including current and merged rsIDs. Novelty was assessed at two levels and reported separately. At the variant level, the lead SNP of each locus counted as reported if it had such an association under its own rsID for any trait. At the locus level, associations were collected for the candidate SNPs of each fixed locus, namely the FUMA candidate SNPs (r2 ≥ 0.6 with a pruned significant SNP) lying inside the locus interval together with the locus lead and pruned significant SNPs. A locus was fully novel when none of its candidate SNPs had an association, novel for brain imaging when associations were present but none for a brain-imaging trait, and previously reported for brain imaging otherwise. Brain-imaging traits were MRI- or PET-derived measures of brain structure, diffusion, signal intensity or function, identified from the reported and mapped trait names; molecular measurements in cerebrospinal fluid or blood and brain diseases without an imaging measure were not counted (Table S2).

### Anatomical assignment of individual variant footprints

Significant voxels of an individual variant were assigned to atlas labels (AAL3 for gray matter and cerebellar lobules, Brainstem Navigator labels thresholded at a probability of 0.35 for the locus coeruleus^57^ and medial parabrachial nuclei^58^, JHU for white matter). Footprints are described either by the percentage of a structure covered or by the percentage of the footprint inside it.

### Construction of SNP T-maps

For each variant and voxel, the signed T statistic was the estimated regression coefficient divided by its standard error. T statistics across all voxels within the common MNI152 brain mask were returned to their three-dimensional coordinates to form the SNP T-map, with sign defined relative to the coded effect allele.

### SNP T-map spatial organization

Analyses used all significant variants over all brain voxels. Moran’s I used binary 26-neighbor adjacency, with one within-mask voxel permutation per map as the null. For bilateral correspondence, each map’s footprint was the 10% of voxels with the largest |T| (194,691), reflected through MNI x = 0 and compared on mirrored voxel pairs, with a sensitivity analysis excluding pairs within 5 mm of the midsagittal plane. Spatial Pearson correlation used continuous signed T with the absolute value applied to the coefficient, on two fixed, disjoint random samples of 20,000 voxels. Map similarity was related to genomic distance by chromosome-specific Spearman coefficients over all same-chromosome pairs, combined by pair counts, and compared with 200,000 randomly sampled pairs on different chromosomes. Distance bins were ≤1, 1-5, 5-10, 10-50 and >50 Mb. The null distribution came from 5,000 permutations of genomic positions among variants within each chromosome, on a fixed panel of 10,000 pairs per chromosome.

### SNP effect morphospace

Voxel-wise T-statistic maps for all significant variants were assembled into a variant-by-voxel matrix over the common mask and standardized across variants at each voxel. Principal component analysis used randomized singular value decomposition (scikit-learn,^104^ svd_solver = ‘randomized’) and the top 30 components were retained; spatial weights were reconstructed as whole-brain maps.

### External annotation of spatial modes

Two hypotheses were fixed before external associations were computed (PC1 absolute weights versus white-matter FA, and PC3 signed cortical weights versus the Yeo somatomotor network), and their two-sided spatial P values were corrected together by Holm’s method; all other annotations formed a single secondary family of 4,560 comparisons controlled by the Benjamini-Hochberg procedure, with no component or term selected by outcome. References comprised the FMRIB58 mean FA template, the Hansen et al. receptor and transporter maps, Neurosynth cognitive-term maps, the neuromaps cognitive gradient and the Yeo networks (Table S14).^33,73,74,89^ Cortical endpoints were the mean signed PC weight among native gray-matter voxels in each Schaefer parcel, with a prespecified minimum of 20 gray-matter voxels per parcel.^31^ Cortical inference used Pearson correlation against 9,999 hemisphere-preserving spherical rotations. For white matter, mean absolute PC weight and mean FA in 8-mm blocks with at least 32 white-matter voxels were compared by Spearman correlation against 9,999 three-dimensional BrainSMASH surrogates;^103^ the surrogates met prespecified variogram-fit criteria.

### Gene mapping and enrichment

Significant associations were annotated with FUMA v1.8.2 SNP2GENE against the 1000 Genomes Phase 3 EUR panel.^100^ The MHC was excluded, and genes were taken from Ensembl v102 restricted to protein-coding transcripts.

Genes were mapped by two criteria only: positionally, within 10 kb of a transcript with CADD ≥ 12.37, and by brain eQTL from PsychENCODE and BRAINEAC (10 brain regions plus the cross-region average), filtered on chromatin state across 13 Roadmap brain epigenomes. 385 of the 618 loci carry at least one mapped gene (Table S3). Specific database identifiers are listed in Table S15.

Over-representation of the mapped gene set was tested with ToppFun against a whole-genome background by hypergeometric test with Benjamini-Hochberg correction within each annotation category.^75^

### Comparison with reported regional-phenotype associations

Reported associations from the UK Biobank BIG40 study^3^ were obtained from the GWAS Catalog full association download (release 2026-11-19), selecting all records for that publication. Reported variants were mapped to GRCh37 autosomal positions. Regional intensity phenotypes were identified by phenotype name, comprising mean-intensity measures of FreeSurfer-segmented structures and cortical gray-white intensity-contrast measures; the two types were analyzed together and separately. Reported lead variants were merged into loci when separated by 250 kb or less. A reported locus was counted as overlapping Brain2M when any of its lead variants lay within 250 kb of a Brain2M genomic risk locus interval, and as LD-supported when a reported lead variant was itself among the Brain2M significant variants or among the candidate variants in LD (r^2^ ≥ 0.6) with a pruned significant SNP. Conversely, a Brain2M locus was counted as coinciding with a reported locus when a reported lead variant lay within 250 kb of its interval. Association strength at shared loci was compared by two-sided Wilcoxon signed-rank test, taking for each reported locus the largest −log10 P across its lead variants and phenotypes and, for Brain2M, the largest lead-SNP −log10 P among the overlapping loci.

### Lookup of disease-associated variants

Associations for twelve brain disorders were taken from the GWAS Catalog full association download^77^ (release 2026-11-19), retaining records at P ≤ 5 × 10^−8^ whose mapped trait was the disorder itself (terms in Table S7). Reported variants with an rsID and an autosomal GRCh38 position were merged into disease loci when separated by 250 kb or less. A disease variant was linked to a Brain2M locus when it was itself a Brain2M significant variant or was among the candidate variants in LD (r^2^ ≥ 0.6, 1000 Genomes EUR) with a pruned significant SNP. The footprint of a link was that of the linked disease variant with the strongest Brain2M association or, where none was significant, of the tagging pruned significant SNP. Voxels were labeled with the Harvard-Oxford cortical and subcortical atlases,^90^ AAL3 cerebellar regions^30^ and, for white-matter tracts, the Juelich atlas^91^ (maximum-probability maps thresholded at 25%, 1 mm), resampled to the Brain2M grid by nearest-neighbor interpolation with nilearn.^102^ Voxels outside all labels were grouped with the lateral ventricles. For the overlap test, disease variants were mapped to GRCh37, and the statistic was the number of disease loci with at least one variant positioned inside a Brain2M interval. The null distribution was obtained by shifting all 618 intervals by one uniformly random offset along the concatenated autosomes with wrap-around (2,000 rotations, seed 20261122), which preserves the number, widths and spacing of loci. As a specificity control, the identical procedure was applied to 17 non-brain traits selected before their results were examined (Table S7), and the fold excesses of the two groups were compared by two-sided Mann-Whitney test. Variant-to-function evidence at each linked locus was classified as a coding (nonsynonymous, stop-gain or frameshift) representative variant, a coding candidate variant, a brain eQTL only, or neither.

### Trait annotation of loci and voxels

For each of the 618 loci, all GWAS Catalog associations (release 2026-11-19) with P < 5 × 10⁻⁸ at a variant that was study-wide significant in Brain2M and belonged to the locus were retrieved, matching by rsID including variants named in multi-variant entries. Associations with brain-imaging phenotypes were analyzed separately from all others. Non-imaging associations were assigned from their mapped EFO trait, by ordered keyword patterns with the first match taken, to nine categories: neurodegenerative traits (Alzheimer’s disease, Parkinson’s disease, other dementias and tauopathies, cognitive decline, and tau and amyloid measures); psychiatric and mood traits; cognition and education; smoking, alcohol use, sleep and related behaviors; stroke and other neurological disease; bone density and joint traits; skull, face and skeletal shape; height and growth; and body size and fat distribution. Cardiovascular and metabolic or lipid traits were added from the broader trait classification for the enrichment analysis. For each locus, the share of its distinct non-imaging publications in each category was computed; for each significant voxel, these shares were averaged over the loci significant at that voxel and the voxel was labeled with the category of largest mean share, or “other or none” when no locus had a publication in any category. Brain-imaging associations were assigned in the same way to eight imaging classes (Figure S11). The keyword patterns are provided with the deposited code.

### Enrichment of trait categories by compartment

Each significant voxel was assigned to one of nine compartments: CSF and white-matter voxels by their distance from the outer edge of the analysis mask (outer versus ventricular CSF at 10 mm; superficial versus deep white matter at 20 mm), gray-matter voxels by AAL3 label (cerebral cortex; hippocampus and amygdala; basal ganglia and thalamus), and infratentorial voxels as cerebellum or brainstem. The unit of analysis was the locus (595 loci with at least one significant voxel in the nine compartments). A locus was assigned to a compartment if it was significant at 10 or more of its voxels, and carried a trait category if it had at least one non-imaging association in that category. For each of the 9 compartments and 11 categories, a logistic regression across loci modeled the trait category on compartment membership with log(1 + number of distinct non-imaging publications) as a covariate, because loci with stronger or wider effects have been studied more and carry more reported traits of every kind. Odds ratios are reported with Wald 95% confidence intervals and two-sided P values, adjusted over the 99 tests by the Benjamini-Hochberg procedure (FDR < 0.05). For the neurodegenerative enrichments, the model was refitted with membership of any of the four deep compartments as the predictor, and again with the category restricted to diagnoses. Eight sensitivity analyses each changed one choice: the minimum voxel count (5, 20 or 50), the outer/ventricular CSF depth threshold (8 or 12 mm), the superficial/deep white-matter threshold (15 or 25 mm), or removal of the SLC39A8 and WNT16 loci, with FDR recomputed within each setting. An association was called robust if it kept its direction at P < 0.05 in all eight settings and not stable if it reached FDR < 0.05 in no more than four.

### Within-parcel directional screen

Starting from all variants with significant voxel-wise associations, we screened AAL3 gray-matter and JHU white-matter territories containing at least 100 tested voxels. A variant-parcel pair qualified when at least 20 voxels in each direction reached the study-wide threshold and the less frequent direction accounted for at least 10% of the pair’s significant voxels. The cancellation index within a significant footprint is 1 − |mean β| / mean |β| over its significant voxels. An anatomical filter removed CSF voxels and voxels within 5 mm of the ventricles. Replication evaluated the identical discovery-defined voxel positions in the held-out sample, with no voxel reselection. For rs7182018, participant-level mean intensity over the positive patch, the negative patch and the whole parcel, and the difference between the patch means, were regressed on G dosage with the 28 covariates in the 33,417 discovery participants. Gray-matter VBM statistics at the same positions were taken from the genome-wide gray-matter scan (6-mm FWHM; below). Twenty fixed discovery-selected variant-parcel units (Table S10) were tested with the same participant-level regressions.

### Regional-phenotype lookup of bidirectional variants

The 1,031 variants of the within-parcel screen were grouped into 20 loci, each named by the protein-coding gene nearest its lead SNP. Associations of these variants with the BIG40 imaging-derived phenotypes were retrieved for every variant from the BIG40 PheWeb server (33k release), which stores associations with P ≤ 0.01, and a variant or locus counted as significant in BIG40 when its smallest P across phenotypes was below the BIG40 threshold (−log_10_ P > 7.5; P < 3.16 × 10^−8^). Each significant locus was assigned the phenotype class of its strongest BIG40 association.

### Follow-up of the CYB561 lead variant

The rs2286571 footprint was compared with the Brainstem Navigator labels described above. The variance explained at the peak voxel was t²/(t² + residual degrees of freedom). Associations of rs2286571 with gene expression were taken from the GTEx v8 single-tissue cis-eQTL results; GTEx does not sample the pons. CYB561 expression in the 29 pontine subregions of the Human Protein Atlas (bulk RNA-seq, normalized transcripts per million; seven locus coeruleus samples) was read from the atlas website. Associations with BIG40 phenotypes were read from the BIG40 PheWeb server (33k release), and a phenotype not listed there was taken to have P > 0.01.

### Registration sensitivity and brightness-shape decomposition

T1-weighted images were aligned to the MNI152 1-mm grid using cortical surface correspondences and subcortical segmentation constraints. A local normal-flow refinement then corrected residual displacement along template edge normals. Tissue brightness was the refined-coordinate intensity residualized against the 28 primary covariates and geometry-derived structure, cortical-ribbon and CSF/non-brain fractions. Boundary shape was the residual deformation beyond the affine transform including the normal-flow correction, high-pass filtered at sigma = 3 mm and projected onto the template edge normal. Each component underwent a separate voxel-wise one-degree-of-freedom GWAS with complete-case analysis, the primary covariates and MAF ≥ 0.01, at P < 5 × 10^−8^ / (2,075,298 × 2) to account for two phenotypes per voxel. Reconstruction was evaluated by mapping FNIRT sampling locations through the inverse alternative-registration transform and comparing original and reconstructed statistics within the same participants. Component-effect contributions were computed as the sum over loci of the component effect multiplied by the sign of the FNIRT effect, divided by the sum of the absolute FNIRT effects, within each reference-locus group; these are signed regression-effect shares, not variance components. To test local combinations, brightness and shape within 4-mm patches were combined by ridge regression to predict FNIRT intensity, with weights fitted on images alone in 8,000 participants of one half of the sample and applied to the other half. The combined phenotype was analyzed at P < 5 × 10^−8^ / 2,075,298 and evaluated at its fixed lead SNP and voxel in the independent sample, requiring allele-aligned directional concordance and two-sided P below 0.05 divided by the number of combination loci. Cross-method regional overlap was summarized after transitive interval merging within 250 kb, a merged region counting as supported when at least one constituent lead met the replication criterion.

### Voxel-based morphometry scans

Gray-matter, white-matter and CSF partial-volume maps from FSL FAST were modulated by the Jacobian determinant of the nonlinear warp to MNI space and smoothed with a Gaussian kernel of 6 mm full width at half maximum (FWHM). Each tissue map was tested voxel-wise in 33,318 participants with the 28 primary covariates, at P < 5 × 10^−8^ / 3,132,730, the number of voxel-wise phenotypes across the three tissues. Loci were defined with the clumping rules of the primary scan, giving 466 VBM loci (Table S16). A Brain2M locus and a VBM locus overlapped when their GRCh37 intervals shared at least one base pair. For the classification of Brain2M loci by component support (Figure 5F), the intervals of Brain2M, brightness and shape loci on the same chromosome were merged transitively when separated by up to 250 kb, and a Brain2M locus was supported by a component when its merged region contained a locus of that component. Component support within variant-parcel pairs (Figure 5E) required, in both the positive and the negative T1 voxel set, at least 20 voxels with a significant component association and at least 10% of all such voxels of the pair.

### Sensitivity to intensity normalization

For each of the 618 loci, the lead SNP and its discovery peak voxel were fixed, and the association was re-estimated after seven treatments of image intensity: none (raw), division by the global brain median (the primary phenotype), by the gray-matter median, by the white-matter median or by the white-matter histogram peak, WhiteStripe normalization ^107^ and Nyúl piecewise-linear histogram standardization ^108^. The comparison used the 31,369 discovery participants outside the 2,048 used to train the Nyúl landmarks, with identical participant exclusions across methods. Agreement with the primary phenotype was summarized by the Pearson correlation of effects and by direction concordance. The SNP heritability of four log-transformed scaling references (whole-brain, gray-matter and white-matter medians and the white-matter peak) was estimated by Haseman-Elston regression in the 33,417 discovery participants, with a permutation P value for the whole-brain median (2,048 permutations), and the 618 lead SNPs were tested for association with each reference at P < 0.05/(618 × 4) (Figures S16D and S16E).

### Replication in held-out UK Biobank participants

For each discovery locus the lead SNP and its discovery peak voxel were fixed before the replication data were examined; no variant, voxel or threshold was reselected, and nearby or genome-wide replication peaks were not substituted. A locus replicated when the two-sided replication P fell below 0.05 divided by the number of loci tested and the allele-aligned direction agreed; all tests, including unsuccessful ones, entered the effect correlation. The replication model used 24 covariates, since imaging-date terms and two discovery covariate dimensions were unavailable and age was approximated as the available age field plus 0.5 years; fixed-peak effect comparisons used discovery recomputed under the matched 24-covariate model, with the 28-covariate results retained as a sensitivity analysis. The replication genome-wide scan used the discovery threshold and clumping rules. Exactly matched variant-voxel pairs required the same GRCh37 position, unordered allele pair and voxel, with no LD proxy.

### External replication in ADNI

Each testable discovery locus contributed one test, using the exact UK Biobank lead SNP where available and otherwise an LD proxy with r^2^ ≥ 0.8, evaluated at the UK Biobank peak voxel with the expected effect direction fixed by discovery. The directional P value was P/2 when the allele-aligned direction matched discovery and 1 − P/2 otherwise, and a locus was confirmed when this fell below 0.05 divided by the number of testable loci for that phenotype. The expected number of confirmations was the sum over loci of the probability of passing this threshold, taking the expected |z| to be the |t| of the UK Biobank replication sample scaled to the allele frequency and effective sample size in ADNI. The observed-to-expected ratio was the slope through the origin of the direction-aligned ADNI z on the expected |z|, with a 95% bootstrap interval.

### Pooled analysis of the discovery and replication samples

Discovery (n = 33,417) and replication (n = 33,098) participants were analyzed jointly (n = 66,515) with a shared additive genetic effect, a cohort indicator and cohort-specific covariates. The scan covered the 8.9 million variants of the discovery scan at all voxels with statistics, and used the study-wide threshold of the discovery scan (two-sided P < 5 × 10^−8^ / 2,075,298). For locus definition, the smallest P of each variant was taken within the spatial quality mask common to the two samples, and the clumping procedure of the discovery scan was applied. This gave 2,834 lead SNPs and 1,162 loci. A pooled locus and a discovery locus overlapped when their intervals shared at least one base. For each of the 618 discovery loci, the pooled statistic of the lead SNP was read at its discovery peak voxel; 602 passed the study-wide threshold. Lead SNPs and loci of both analyses are listed in Table S13.

## QUANTIFICATION AND STATISTICAL ANALYSIS

Spatial null models and permutations were run in Python; over-representation analysis was run on the ToppFun web server. Unless stated otherwise, n denotes the number of spatial units (voxels, blocks or parcels) or of variant pairs, not the number of participants, and spatial units are not independent participant replicates.

The primary significance threshold throughout is P < 5 × 10^−8^ / 2,075,298 = 2.41 × 10^−14^, except for the two-phenotype component scans, which use P < 5 × 10^−8^ / (2,075,298 × 2), and the VBM scans, which use P < 5 × 10^−8^ / 3,132,730. Tissue-class heritability was compared by two-sided Wilcoxon rank-sum test; because neighboring voxels are not independent, this P value is nominal, and the difference was assessed by spatial-block resampling (Figure S1). Effects are per copy of the counted allele in units of the residual phenotype SD. Boxplots show medians, interquartile ranges and whiskers extending to the most extreme observation within 1.5 interquartile ranges.

Empirical P values from permutations, rotations and surrogates were computed as (1 + number of null statistics at least as extreme as observed) / (number of null draws + 1). For the disease lookup, significance across the twelve disorders was set at P < 0.05/12; the rotation null preserves locus number, width and spacing but not gene density. Variants, voxels and variant pairs are not independent because of linkage disequilibrium and spatial autocorrelation, so their counts are descriptive and no test assuming independence was applied to them; fractions and correlations across replicated loci are likewise reported without P values.

## SUPPLEMENTAL EXCEL TABLE TITLES AND LEGENDS

**Table S1.** Lead SNPs of the 618 discovery loci, related to Figure 2D and STAR Methods. Sheet “Lead SNPs” lists the 1,025 lead SNPs (r² < 0.1) with locus index, GRCh37 position, minimum P across voxels, their pruned significant SNPs (r² < 0.6), a lead-SNP flag and GWAS Catalog status (647 have no Catalog association under their own rsID); sheet “Pruned SNPs” lists the significant SNPs remaining after LD pruning at r² < 0.6 with the same annotation (345 of the 618 locus leads have no Catalog association under their own rsID).

**Table S2.** Fixed discovery loci, their annotation and previously reported associations, related to Figures 2D and 6, Table 1 and Figure S8. Sheet “Loci” gives, for each of the 618 loci, the GRCh37 interval, lead SNP, numbers of variants, pairs and voxels, footprint composition and peak, cytoband, nearest genes, functional annotation of the lead SNP, brain territory, fixed-peak replication, GWAS Catalog novelty class (known brain imaging 421, other traits only 111, fully novel 86) and relevance of reported traits to voxel intensity (I 44, S 377, B 34, N 77, none 86). Loci are ranked by the peak −log_10_ P of their lead SNP (column rank_by_peak_P). Relevance classes: I, at least one T1/T2 signal-intensity-type trait reported at the locus (tissue intensity or intensity contrast, iron content, myelin, magnetization transfer or white-matter hyperintensity); S, brain-imaging traits of structure, morphometry or diffusion only; B, brain-related non-imaging traits only; N, non-brain traits only. Sheet “GWAS Catalog associations” lists the 38,530 genome-wide significant associations (release 2026-11-19) at the candidate SNPs of each locus.

**Table S3.** Positionally and eQTL-mapped protein-coding genes, related to Figures 3E and 3F. 1,055 Ensembl gene IDs (1,052 gene symbols) mapped by position or brain eQTL, with mapping evidence and linked loci.

**Table S4.** GO biological process and disease and GWAS trait enrichment of mapped genes, related to Figures 3E and 3F. ToppFun over-representation results for the 1,052 mapped genes. Sheet “GO biological process” lists the 800 GO biological process terms and sheet “Disease and GWAS traits” the 775 disease and trait gene sets (GWAS, DisGeNET, ClinVar, OMIM and Alliance sources) returned at Benjamini-Hochberg FDR < 0.05, with hit counts, fold enrichment and the mapped genes in each term.

**Table S5.** Comparison of Brain2M loci with reported BIG40 associations, related to **Figure** 3. Sheet “Summary” gives overlap counts for the 84 T1 intensity phenotypes and for all 3,935 BIG40 phenotypes; “Reported leads” lists the 797 reported BIG40 lead variants with their Brain2M status and locus; “P value comparison” gives the largest reported −log10 P at each BIG40 locus and at the overlapping Brain2M loci.

**Table S6.** Brain2M loci linked to risk variants for twelve brain disorders, related to Figure S8. Sheet “Linked loci” has one row per linked locus (71) with representative variant, footprint and variant-to-function evidence; “Disorder-locus links” has one row per link (107) with footprint shares by structure and the reported disease variant.

**Table S7.** Overlap of disease loci with Brain2M loci against rotation nulls, related to Figure S8A. Sheet “Disorders” gives observed and null overlap, fold and empirical P for the twelve disorders and their union under genome-wide and within-chromosome rotation; “Non-brain controls” gives the same test for 17 control traits; “Mapped-trait terms” lists the GWAS Catalog terms used per disorder.

**Table S8.** Trait enrichment of loci by brain compartment, related to Figure 4. Sheet “All tests” gives the 99 compartment-trait models (odds ratio, 95% CI, P, FDR); “Sensitivity” gives the 14 significant associations (11 enrichments and 3 depletions) across eight sensitivity analyses; “Neurodegenerative loci” lists the 21 loci behind the four neurodegenerative enrichments.

**Table S9.** Within-parcel bidirectional variant-parcel pairs, related to Figure 5A. Sheet “Bidirectional pairs” lists the 1,927 pairs with at least 20 significant voxels in each direction and a minority fraction of at least 10%; “Criteria sensitivity” gives counts under alternative minimum counts with and without chromosome 17; “All screened pairs” lists all 162,956 screened variant-parcel footprints.

**Table S10.** rs7182018 patch analyses, gray-matter VBM and twenty fixed variant-parcel units, related to Figure 5 and Figures S12 and S13. Sheets give the participant-level effects of rs7182018 on patch and parcel intensity, the statistics of the genome-wide gray-matter VBM scan (6-mm FWHM) at each of the 2,355 positions with a summary of their signs, and the discovery and replication results for twenty fixed variant-parcel units.

**Table S11.** Fixed-peak replication of all 618 prespecified tests in held-out UK Biobank participants, related to Figures 6A and 6B. Discovery (24- and 28-covariate) and replication statistics for the lead SNP of each locus at its discovery peak voxel, with direction concordance and replication call.

**Table S12.** ADNI fixed-peak replication across the three phenotypes, related to Figures 6D, 6E and S14E. Each UK Biobank discovery locus was tested once in ADNI at its UK Biobank peak voxel with the lead SNP or an LD proxy, one-sided in the discovery direction, with a Bonferroni threshold over the testable loci of each phenotype. Sheet “Summary” gives the counts; “FNIRT intensity” (587 loci), “Tissue brightness” (370) and “Boundary shape” (535) give the test at each locus. Statistic, mixed-model score z.

**Table S13.** Lead SNPs and loci of the pooled UK Biobank analysis, related to Figure 6 and STAR Methods. Sheets “Primary_leads” (2,834 lead SNPs) and “Primary_loci” (1,162 loci) give the primary analysis within the common spatial quality mask: GRCh37 interval, index SNP, effect allele and frequency, peak voxel with MNI coordinates, per-allele effect, T, −log_10_ P, number of significant voxels and overlap with the 618 discovery loci. “Sensitivity_leads” (2,857) and “Sensitivity_loci” (1,170) give the same without the additional mask. Sheet “Guide” defines the columns.

**Table S14.** External reference maps, sources and checksums, related to Figures S6 and S7 and STAR Methods.

**Table S15.** Functional-annotation database identifiers, related to STAR Methods. The complete FUMA SNP2GENE parameter file, with eQTL sets, Roadmap epigenomes and annotation datasets, one identifier per row (184 rows).

**Table S16.** Loci of the voxel-based morphometry scans, related to Figure S16A and STAR Methods. The 466 loci of the voxel-wise GWAS of Jacobian-modulated gray-matter, white-matter and CSF partial volumes (6-mm FWHM), with their overlap with the 618 Brain2M discovery loci.

